# ReNU syndrome-associated *RNU4-2* variants remodel nuclear speckles and delay neuronal maturation

**DOI:** 10.64898/2026.12.02.26369524

**Authors:** Koenraad De Wispelaere, Kajus Merkevicius, Chantal Thys, Zafiirah Baurhoo, Rameen Shah, Daniel Greene, Changrui Xiao, Emmanuèle C. Délot, Eric Vilain, Seth I. Berger, Eva Morava, Tamas Kozicz, Kathleen Freson, Ernest Turro

## Abstract

Pathogenic variants in *RNU4-2*, which encodes a U4 spliceosomal small nuclear RNA (snRNA), cause ReNU syndrome. Given the central role of U4 snRNA in pre-mRNA splicing, the pathogenesis of ReNU syndrome has been tentatively attributed to aberrant splice site usage. Here, we derived a seven-event splicing score from lymphocytes of 19 cases and 21 controls that near-perfectly discriminated a further 14 cases from 8,260 controls across two whole blood datasets, and that correlated with variant location and clinical severity. However, the signal was concentrated in few, mostly frame-preserving events with modest effect sizes. To explore other mechanisms, we generated isogenic human induced pluripotent stem cells (iPSCs) carrying the two most common recurrent *RNU4-2* variants, n.64_65insT and n.77_78insT, in heterozygous and homozygous states, and differentiated them into neural stem cells (NSCs), neurons and brain organoids. Although the lymphocyte score increased with mutant allele dosage, splicing alterations remained modest in iPSC-derived cells. Examination of RNA-processing nuclear compartments revealed enlarged nuclear speckles in mutant NSCs. Mutant iPSCs and NSCs each had very few differentially expressed genes, while neurons displayed extensive transcriptional dysregulation reflecting both delayed maturation and alterations in nucleosome organisation, DNA replication and RNA splicing. Mutant organoids showed transiently delayed growth, reduced survival and depletion of cerebellar-like neuronal populations, consistent with impaired neurodevelopment. These findings suggest that disrupted nuclear RNA-processing homeostasis is an early consequence of *RNU4-2* dysfunction that precedes impaired neuronal maturation.

---

Small nuclear RNAs (snRNAs) are short non-coding RNAs approximately 100–200 nucleotides long that function primarily as essential components of spliceosomes, the large ribonucleoprotein complexes that catalyse pre-mRNA splicing^1^. Among major spliceosomal snRNAs, variants in *RNU4-2*^2–5^, *RNU2-2*^6–10^, *RNU5B-1*^7,11^, and several *RNU6* paralogs^4^ have recently been associated with dominant and recessive neurodevelopmental disorders (NDDs) and dominant retinal degeneration, highlighting the critical role of snRNA function in human development and tissue homeostasis.

The *RNU4-2*-associated NDD ReNU syndrome was the first of these disorders to be described and is estimated to be the most prevalent of all known autosomal NDDs^2^, but its disease mechanism remains unknown. ReNU syndrome is characterised by developmental delay, intellectual disability, hypotonia, feeding difficulties, epilepsy, behavioural abnormalities and variable skeletal manifestations^2,3,11,12^. Pathogenic variants are almost always *de novo* and cluster within two U4–U6 pairing elements, the quasi-pseudoknot (n.62–70) and part of stem III (n.73–79), which position the U6 ACAGAGA box to recognise the 5′ splice site during spliceosome assembly^2^. The recurrent n.64_65insT insertion is the most common pathogenic variant and is generally associated with more severe clinical manifestations than variants in the stem III region, such as the recurrent n.77_78insT insertion^2,3,11,13,14^. U4-2 expression in ReNU cases is normal to modestly elevated relative to controls^5^, indicating that the variants impair U4-2 function rather than reduce its abundance.

Given the central role of U4 snRNAs (encoded by the paralogs *RNU4-1* and *RNU4-2*) in the major spliceosome^15^, aberrant pre-mRNA splicing has been proposed to mediate the pathogenesis of ReNU syndrome. Consistent with this, three transcriptomic studies of blood cells from affected individuals have identified alterations in 5′ splice site usage^3,11,16^. However, despite the severity of the clinical phenotype, the reported changes are small in number, modest in effect size and exhibit poor replication across studies: altered splicing of *MAP4K4* is the only event reported in all three cohorts. Such limited changes in splicing may be a consequence of U4-2 dysfunction rather than a mediator of disease, raising the possibility that other aspects of spliceosome or nuclear RNA homeostasis underlie the pathogenesis of ReNU syndrome. Furthermore, splicing alterations have not yet been assessed in disease-relevant neuronal models.

snRNAs do not function in isolation but assemble with a heptameric ring of Sm or Sm-like (LSm) proteins and numerous associated proteins to form small nuclear ribonucleoproteins (snRNPs), the functional building blocks of the spliceosome^17^. Following cytoplasmic Sm-core assembly and nuclear re-import, newly assembled U snRNPs transiently accumulate in Cajal bodies, nuclear condensates enriched in spliceosomal snRNPs, snRNA-processing factors (including SMN, PHAX and hTGS1), scaRNAs, snoRNPs and basal transcription machinery^18,19^. Within Cajal bodies, snRNPs, including the U4/U6•U5 tri-snRNP, undergo maturation and assembly before being released into nuclear speckles, dynamic membraneless compartments rich in spliceosomal snRNPs, serine/arginine-rich splicing factors and additional factors involved in transcription, pre-mRNA processing and RNA export^18,19^. Disruption of snRNP biogenesis factors such as SMN, PHAX or hTGS1 alters Cajal body integrity, impairs snRNP maturation and nuclear trafficking, and can affect snRNA abundance, linking defective snRNP homeostasis to aberrant RNA processing and splicing^19–21^. Because ReNU syndrome variants lie in elements that mediate U4–U6 pairing, they could perturb tri-snRNP assembly or trafficking through these nuclear compartments.

Here, we investigated the molecular and cellular consequences of ReNU syndrome-associated *RNU4-2* variants. Using previously published lymphocyte transcriptomes^11^, we trained a predictive splicing signature, which we validated in two independent whole-blood cohorts. We then generated isogenic human iPSC lines carrying the recurrent pathogenic variants n.64_65insT and n.77_78insT in heterozygous and homozygous states, and differentiated them into NSCs and neurons to determine whether the signature was preserved in neural cell types. We examined the effects of the variants on neural development in neuronal cultures and brain organoids. Finally, through bulk and single cell transcriptomic profiling of cells and organoids, respectively, and quantitative analyses of Cajal bodies and nuclear speckles, we investigated how *RNU4-2* dysfunction affects RNA processing, nuclear organisation and neuronal maturation.

## Results

### ReNU syndrome is marked by few but highly discriminative splicing events

To identify a disease-associated splicing signature that could be applied to more disease-relevant cellular models, such as iPSC-derived neuronal cells, we analysed the RNA-seq dataset from Nava et al.^11^, which represents the largest published cohort to date, comprising cultured lymphocytes from 19 individuals with ReNU syndrome and 21 individuals with other NDDs as controls. We fitted thresholded ridge regression models, retaining the *k* splicing events with the largest coefficients, and assessed performance by leave-one-out cross-validation (LOOCV). The area under the receiver operating characteristic curve (AUC) was 1 for all values of *k*≥4 and the separation in mean predicted log-odds between cases and controls reached a plateau at *k*=6 (**Fig. 1a**). We selected the *k*=7 model to provide added redundancy across cell types where individual events might be less informative. The predicted log-odds broadly tracked clinical severity (**Fig. 1b**) and variant location, with variants in the quasi-pseudoknot, including n.64_65insT, scoring higher than variants in the stem III region (**Fig. 1c**).

**Fig. 1.**
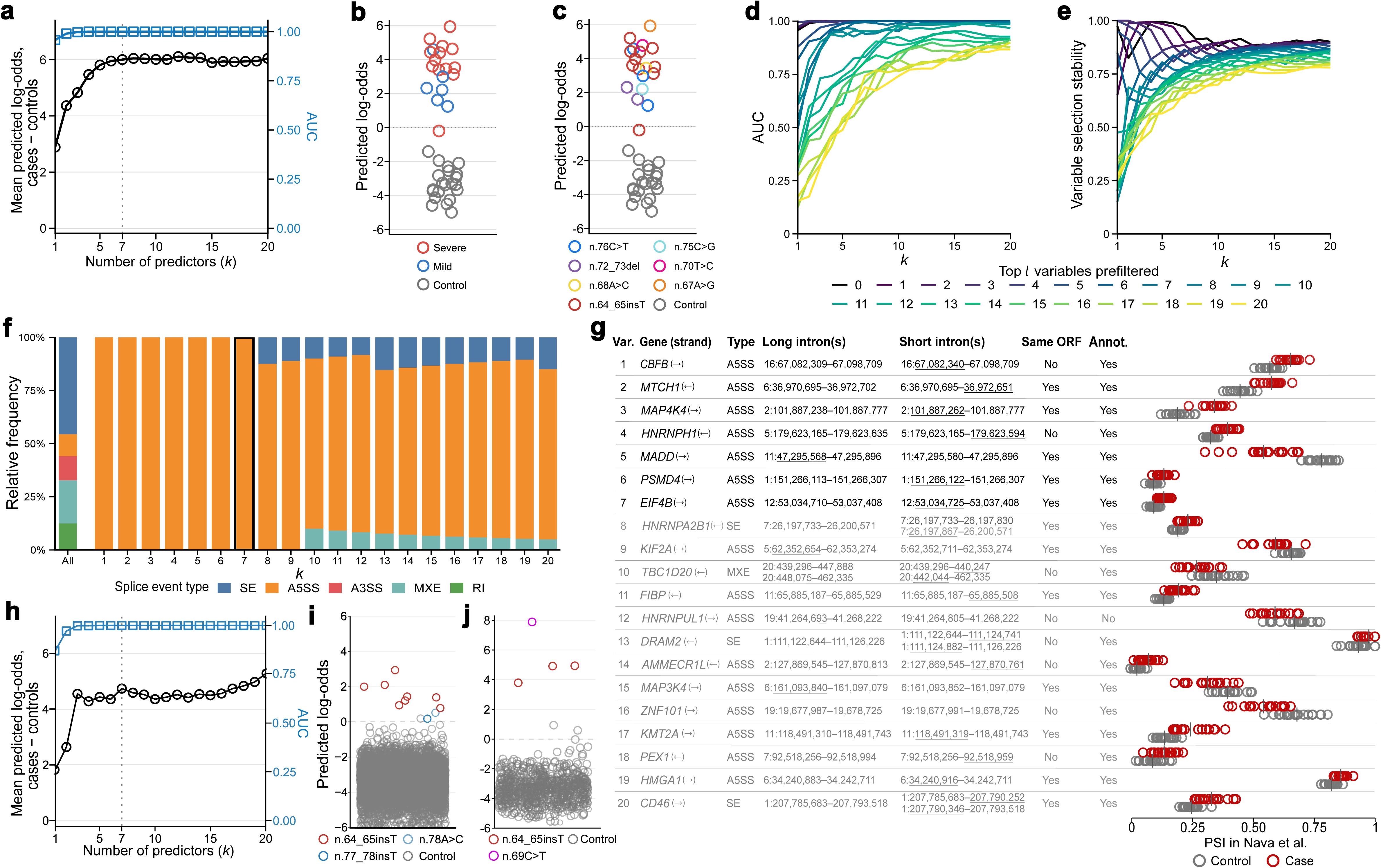
ReNU syndrome is marked by few but highly discriminative splicing events. **a**, Performance of classifiers comprising the top *k*=1–20 ranked splicing events, in cultured lymphocyte RNA-seq data from 19 individuals with ReNU syndrome and 21 controls with other NDDs (ref. Nava et al.^11^). Black, mean difference in predicted log-odds between cases and controls; blue, AUC; both estimated by LOOCV. The dotted line marks the selected seven-event classifier (*k*=7). **b**,**c**, LOOCV predicted log-odds from the seven-event classifier, by clinical severity (**b**) and pathogenic *RNU4-2* variant (**c**). **d**, AUC across *k*=1–20 after excluding the top *l* ranked events before event selection, for *l*=0–20. **e,** Variable selection stability in the analyses shown in d, calculated as the mean proportion of the top *k* full-data model splice events recovered among the top *k* selected splice events in each leave-one-out fold. **f**, Splice event types among all eligible events (All) and among the events in classifiers with *k*=1–20. SE: skipped exon; A5SS: alternative 5′ splice site; A3SS: alternative 3′ splice site; MXE: mutually exclusive exons; RI: retained intron. The seven-event classifier is outlined. **g**, The top 20 ranked events, showing gene, strand, event type, coordinates of the long and short introns, whether the shift preserves the open reading frame (ORF), and whether the splice sites overused in cases are annotated. The splice sites that are preferentially used in cases are underlined. Right, PSI for cases (red) and controls (grey) in the lymphocyte data; vertical bars, group means. Events 1–7 comprise the selected classifier. **h**, Performance in an independent NGRL whole-blood RNA-seq cohort comprising 10 individuals with ReNU syndrome and 7,489 controls, for classifiers with *k*=1–20 derived in the lymphocyte data. Colours and the dotted line as in **a**. **i**, Predicted log-odds from the seven-event classifier in the NGRL cohort for individuals with ReNU syndrome and other rare diseases. **j**, Predicted log-odds from the seven-event classifier in the UCI-GREGoR cohort for individuals with ReNU syndrome and other rare diseases.

The predictive signal was confined to very few events. When we removed the *l* most informative events before model fitting, the LOOCV AUC fell sharply as *l* increased (**Fig. 1d**). Even with *k*=20 variables, the AUC only reached 0.87 after removing *l*=20 variables. Models were also much less stable across folds as *l* increased (**Fig. 1e**). Thus, an accurate and stable signature could not be derived without the top-ranked events.

The selected events were almost exclusively alternative usage of 5′ splice site (A5SS): all events in models with *k*<8 were of this type, compared with 10.3% of all events tested (**Fig. 1f**). All but one of the top 20 events involved a shift between two known splicing sites annotated in Ensembl, rather than usage of a cryptic splice site. The differences in percent spliced in (PSI) between cases and controls were modest (**Extended Data Fig. 1a**), and most of the splice junctions preferentially used in cases preserved the same open reading frame (**Fig. 1g, Supplementary Table 1**). The ability of the score to discriminate by pathogenic variant location was concentrated in specific events such as those in *MTCH1*, *HNRNPH1* and *EIF4B* (**Extended Data Fig. 1b**).

We validated the signature in two whole-blood RNA-seq datasets. First, we computed the score in 7,499 participants in the National Genomic Research Library (NGRL)^22^, of whom 10 had ReNU syndrome. The seven-event signature, with coefficients frozen as estimated in the lymphocyte data, achieved an AUC of 1−1.34×10⁻⁵ (**Fig. 1h**). Only one of the 7,489 controls, an individual with Charcot-Marie-Tooth disease, scored marginally above the lowest-scoring case (log-odds 0.191 vs. 0.183). Only two cases had a stem III variant instead of the common n.64_65insT variant, and they were the two lowest-scoring cases, suggesting that the association between our signature’s score and variant location (and therefore clinical severity) is preserved in whole blood (**Fig. 1i**). Second, we computed the score in 755 participants in UCI-GREGoR^23^, of whom four had ReNU syndrome. The signature perfectly discriminated the cases from the controls and scored the single case with n.69C>T above the three with n.64_65insT, suggesting it may be more severe (**Fig. 1j**).

Given the neurological manifestations of ReNU syndrome, we established isogenic stem cell models to investigate whether pathogenic *RNU4-2* variants cause more pronounced splicing alterations during neuronal differentiation. Starting from a single wild-type (WT) iPSC line, we introduced each of the two most common recurrent variants, n.64_65insT and n.77_78insT, by genome editing. Heterozygous and homozygous clones carrying each variant were selected and expanded (**Fig. 2a**). Although homozygous individuals are not known to exist, we reasoned that complete replacement of WT with mutant U4-2 snRNA might amplify the molecular and cellular consequences of the mutations, making them easier to study.

**Fig. 2.**
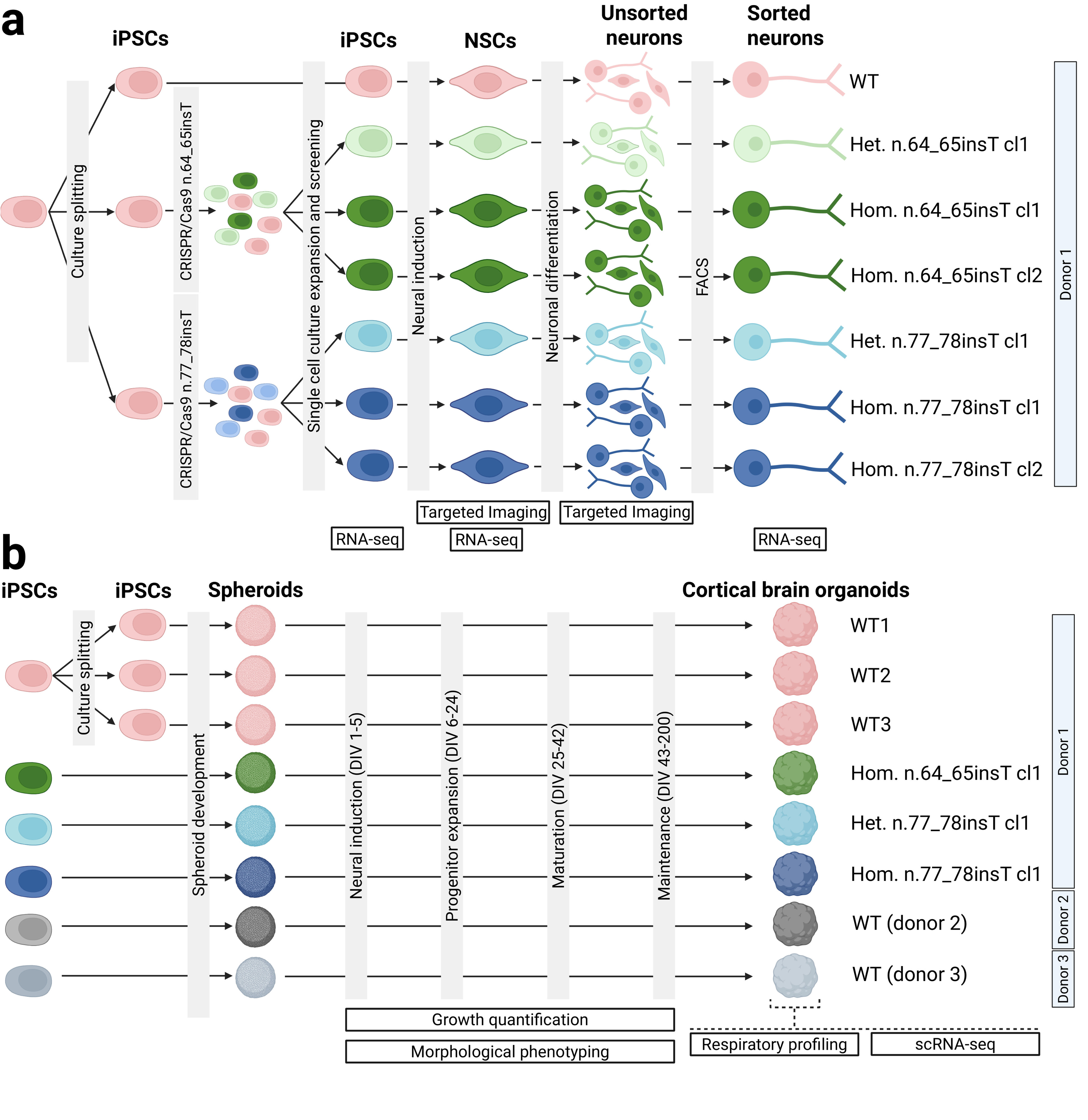
Cellular and brain organoid models of ReNU syndrome. **a**, We generated a series of isogenic iPSC lines from a single donor. The parental iPSC culture was split, and the *RNU4-2* n.64_65insT and n.77_78insT variants were introduced into two of the resulting cultures by CRISPR/Cas9 engineering, followed by single-cell expansion and screening. Unedited WT cultures and heterozygous and homozygous clones were differentiated from iPSCs through NSCs (day 8) to neurons (day 25). Neurons were analysed before and after fluorescence-activated cell sorting (FACS). Bulk RNA-seq was performed at the iPSC, NSC and neuronal stages, with targeted imaging at the NSC and neuronal stages. **b**, Brain organoids were generated from three WT cultures and three mutant lines from the same donor, and from two WT cultures from additional donors. Organoids were followed through spheroid development, neural induction, progenitor expansion, maturation and maintenance. Organoid number, size and morphology were quantified at successive time points. Mature organoids were phenotyped by scRNA-seq and respiratory profiling.

We differentiated the isogenic iPSCs into NSCs and neurons (**Fig. 2a**). Mutant and WT isogenic iPSC lines displayed comparable morphology and growth characteristics, and no overt abnormalities were observed during neural induction into NSCs (**Extended Data Fig. 2a**). During further neuronal maturation, day 18 neurons extended neurites and established complex cellular networks, and by day 22 expressed both presynaptic and postsynaptic markers consistent with neuronal maturation (**Extended Data Fig. 2b**). To enrich for neurons, we sorted cells by FACS on light-scatter properties (**Extended Data Fig. 2c**). The sorted populations, which overexpressed markers *MAP2*, *PAX6* and *DCX*, and underexpressed *NES* relative to NSCs (**Extended Data Fig. 2d**), were subjected to transcriptomic analysis. RNA-seq of 29 samples confirmed expression of stage-appropriate markers of iPSCs, NSCs and neurons (**Extended Data Fig. 2e**, **Supplementary Table 2**). To facilitate further functional studies, we also differentiated the isogenic iPSCs into brain organoids generated with a dorsal forebrain protocol^24^, which we supplemented with organoids differentiated from two additional (anisogenic) donors to place the effects of the mutations in the context of variability between donors (**Fig. 2b**, **Supplementary Table 3**).

Given our isogenic cell line sample sizes were insufficient to train cell-type-specific signatures, we applied the seven-event splicing signature from lymphocytes to 29 transcriptomes with different variants and genotypes from iPSCs, NSCs and sorted neurons (**Fig. 2a**). Because the signature was trained on individuals with heterozygous variants and controls, we derived the normalisation parameters for each cell type using only WT and heterozygous samples. Homozygous samples were then projected onto the same scale to ensure comparability with the training data. The signature retained predictive information in these samples, although performance varied by cell type, with the strongest separation in NSCs and weaker separation in iPSCs and neurons (**Fig. 3a**). Notably, classifier scores were generally higher in homozygous than heterozygous mutant lines, consistent with a dosage-dependent effect of *RNU4-2* dysfunction on the splicing signature. Despite this, the underlying splicing abnormalities remained modest (**Fig. 3b**), with most informative events exhibiting only limited shifts in junction usage.

**Fig. 3.**
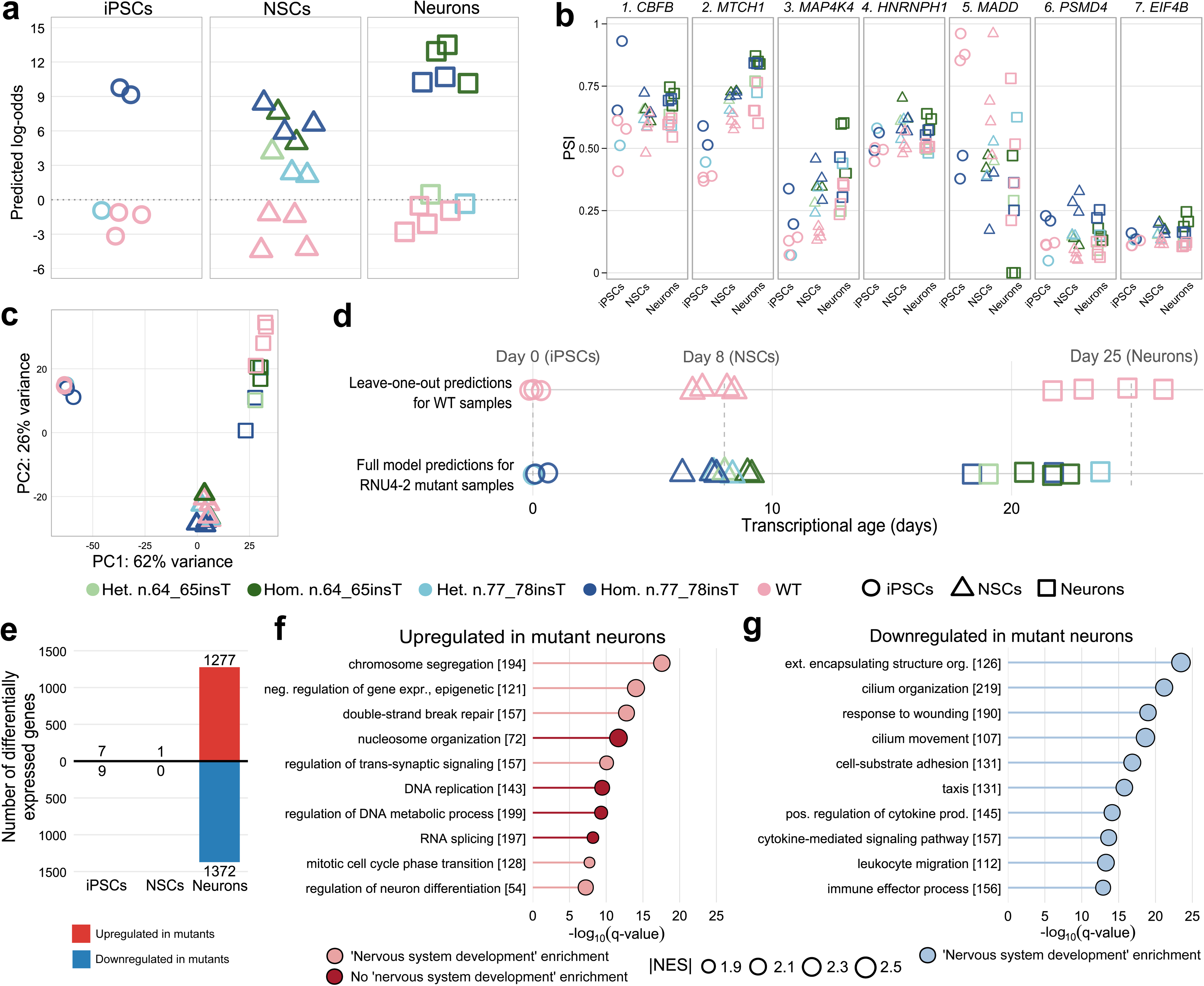
Transcriptomic consequences of *RNU4-2* variants during neuronal differentiation. **a,** Application of the *RNU4-2* splicing panel to bulk RNA-seq data across the iPSC, NSC and neuronal stages. Points show the logit-transformed predicted probability for individual samples. **b,** PSI values of WT and *RNU4-2* mutant iPSCs, NSCs and neurons for events in the *RNU4-2* panel. Colours indicate genotype and point shapes indicate developmental stage. **c,** Principal component analysis of batch-corrected variance-stabilized gene-expression data, with PC1 and PC2 explaining 62% and 26% of the variance, respectively. Colours indicate genotype and point shapes indicate developmental stage. **d,** Transcriptional age estimated using a partial least-squares model trained exclusively on WT samples. Upper row shows leave-one-out predictions for WT samples; lower row shows predictions from the full WT-trained model applied to *RNU4-2* mutant samples. Dashed lines indicate the expected developmental ages of iPSCs (day 0), NSCs (day 8) and neurons (day 25). **e,** Numbers of differentially expressed genes between mutant and WT cells at each developmental stage (Benjamini–Hochberg-adjusted *P*<0.05); positive and negative bars indicate genes up and downregulated in mutant cells, respectively. **f,g,** Gene set enrichment analysis (GSEA) of Gene Ontology Biological Process terms positively (**f**) and negatively (**g**) enriched in *RNU4-2* mutant neurons relative to WT neurons. Horizontal position indicates –log_10_(*q*-value), point size indicates the absolute normalised enrichment score (|NES|), and colour distinguishes whether leading-edge genes are nominally enriched for ‘nervous system development’ (GO:0007399). Numbers in brackets indicate the number of leading-edge genes contributing to each enrichment.

The overall breakdown of spliced alignments by inclusion of canonical or noncanonical splice donors or acceptors was stable across variants and genotypes (**Extended Data Fig. 3a**). The 148 differentially used A5SS events previously reported by Nava et al. showed only modest replication, particularly in NSCs and neurons (**Extended Data Fig. 3b**). Differential splicing analysis with rMATS identified 2,947 distinct differential A5SS events across iPSCs, NSCs and neurons (FDR<0.05). Most of these (2,620; 88.9%) were significant in only one cell type. Of the 327 events significant in at least two cell types, 235 (72%) had the same direction of effect in both cell types. Of the 33 events significant in all three cell types, 28 (85%) were concordant in their direction of effect across all cell types. These 28 events included only four of the 148 A5SS events previously reported by Nava et al. (in *MTCH1*, *MAP3K4*, *DPM1*, *THOC2*) (**Extended Data Fig. 3c**; **Supplementary Tables 4–9**).

Thus, although our signature reproducibly detects U4-2 dysfunction and shows clear biomarker potential in blood, it reflects modest shifts at a small number of events, and few splicing changes were shared across cell types. These findings suggest that widespread missplicing alone may not account for the pronounced neurodevelopmental phenotype observed in ReNU syndrome.

### Mutant neurons exhibit extensive transcriptional dysregulation and delayed maturation

Principal component analysis of transcriptomes from iPSCs, NSCs and neurons showed that samples separated primarily by differentiation stage (**Fig. 3c**). However, while mutant and WT samples clustered together at the iPSC and NSC stages, mutant neurons lay closer to NSCs than WT neurons did, suggesting that differences in gene expression emerge during neuronal differentiation.

To characterise differences in developmental progression, we trained a partial least squares regression model on WT transcriptomes that predicts differentiation day. In LOOCV the model accurately predicted the differentiation day of WT samples, with mean absolute errors of 0.17, 0.69 and 1.70 days at the iPSC, NSC and neuronal stages, respectively (**Fig. 3d**). We then applied the model to mutant transcriptomes. Predicted differentiation day did not differ significantly between WT and mutant in iPSCs and NSCs, but mutant neurons were predicted to be a mean of 3.93 days younger than WT neurons (*P*=0.023; *t*-test).

Differential gene expression analysis revealed very few significant changes in iPSCs and NSCs, with only seven upregulated and nine downregulated genes in mutant iPSCs, and a single upregulated gene in mutant NSCs (**Fig. 3e, Extended Data Fig. 4a–c, Supplementary Tables 10 and 11**). In contrast, there were extensive changes in mutant neurons, with 1,277 significantly upregulated and 1,372 significantly downregulated genes (**Fig. 3e, Extended Data Fig. 4a, Supplementary Table 12**). We hypothesized that these differences may in part reflect the relative immaturity of mutant neurons. Indeed, they had sustained expression of several proneural transcription factors, including *HES6*, *NEUROG1*, *NEUROG2*, and *ASCL1,* which are normally expressed during early neuronal differentiation and decline as neurons progress towards terminal maturation^25,26^. Further supporting this interpretation, in most enriched biological process pathways (**Supplementary Table 13**), the leading-edge genes were nominally over-represented for genes annotated with the ‘nervous system development’ Gene Ontology (GO) term (Fisher’s exact test) (**Fig. 3f,g**). The exceptions were ‘nucleosome organisation’, ‘DNA replication’, ‘regulation of DNA metabolic process’ and ‘RNA splicing’, pointing to a subset of gene expression changes in mutant neurons that are not readily explained by neuronal immaturity.

### *RNU4-2* variants impair early organoid growth and alter mature cellular composition

Mutant organoids were initially similar in size to WT organoids but grew more slowly during progenitor expansion (**Fig. 4a, Extended Data Fig. 5**). The ratio of mutant to WT geometric mean area was lowest at day in vitro (DIV) 17 (0.23-fold; 95% CI 0.14–0.39; *P*=1.5×10^-3^, *t*-test), a deficit far larger than the largest difference between the three WT donors (**Fig. 4b**). Mutant organoids then recovered during maturation, and from DIV 35 onwards their size no longer differed significantly from that of WT organoids. Organoids were lost through death (shrinkage or disintegration) and through fusion with neighbouring organoids, as observed qualitatively during culture. Mutant lines lost more organoids early in culture (**Fig. 4c**). Between DIV 10 and DIV 35, weekly retention was lower in mutants than in WT lines (ratio 0.83; 95% CI 0.76–0.92; *P*=7.3×10^-3^, *t*-test), exceeding the largest difference between WT donors, whereas retention did not differ significantly at later intervals (**Fig. 4d**). By DIV 97, 32–42% of the organoids counted at DIV 10 remained in mutant lines, compared with 43–58% in isogenic WT lines and 63% in both anisogenic WT lines. Peripheral translucency, a proxy for developmental progression and neuroepithelial organisation^27^, was delayed in mutant organoids by three to four weeks (**Fig. 4e, Extended Data Fig. 5**). In all five WT lines, translucency peaked at DIV 13, when it was observed in 98–99% of organoids, whereas in mutant lines it was present in only 6–11% of organoids at DIV 13 (odds ratio vs. isogenic WT lines 1.6×10^-3^; 95% CI 4.5×10^-4^–5.9×10^-3^; *P*=1.6×10⁻⁴) and peaked later, at DIV 35–41 (76–81%) (**Fig. 4e,f**). The reduction was significant at DIV 13–17 and exceeded the largest difference between WT donors from DIV 10 to 17. *RNU4-2* variants thus delayed early organoid growth and neuroepithelial organisation and were associated with greater early organoid loss, but mutant organoids eventually reached a size similar to that of WT organoids.

**Fig. 4.**
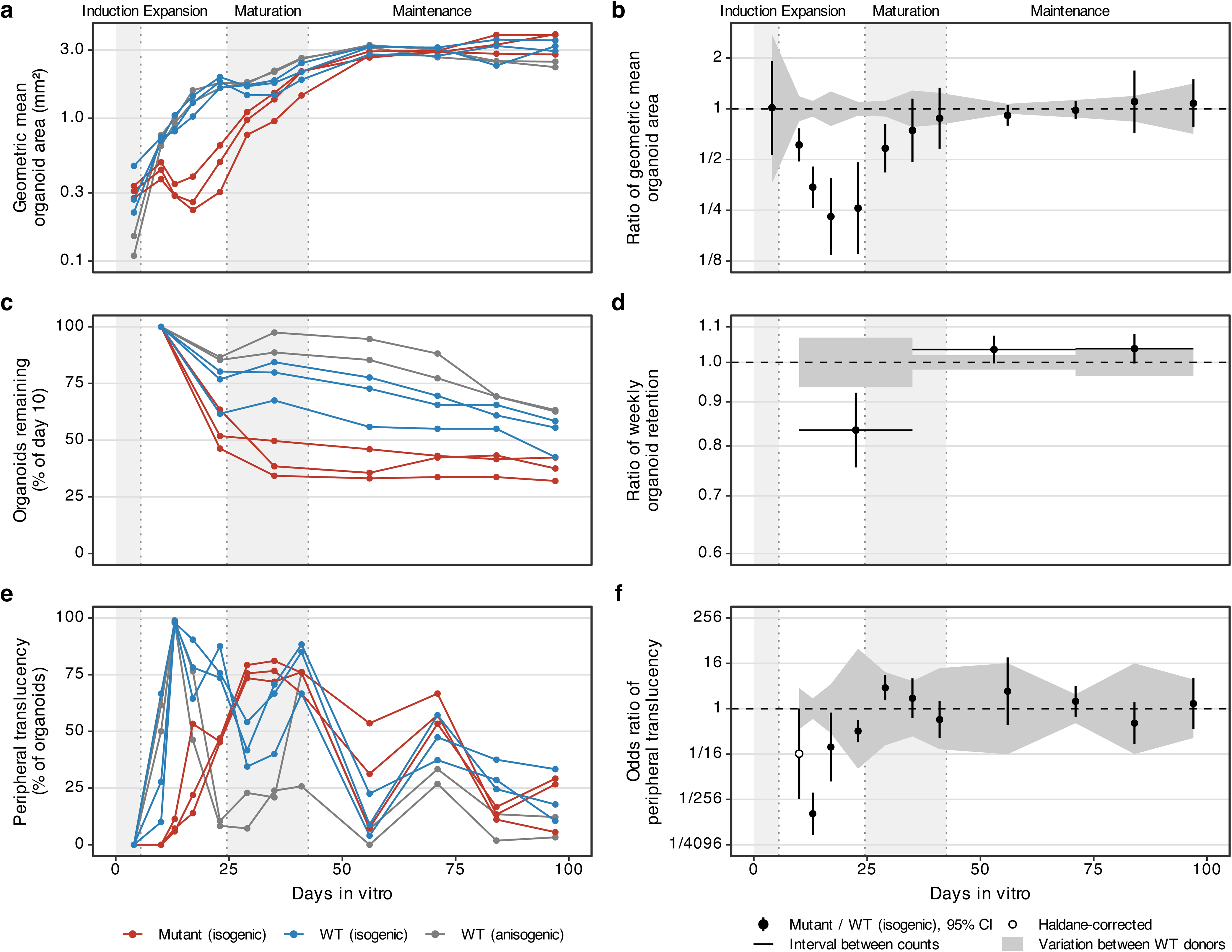
*RNU4-2* variants delay the growth and neuroepithelial organisation of brain organoids. **a**, Geometric mean area of organoids from each line at each time point. **b**, Ratio of geometric mean organoid area between mutant and isogenic WT lines. **c**, Number of organoids remaining in each line, as a percentage of the number at DIV 10. **d**, Ratio of weekly organoid retention between mutant and isogenic WT lines over the intervals DIV 10–35, 35–71 and 71–97; horizontal lines span each interval. **e**, Percentage of organoids from each line with peripheral translucency at each time point. **f**, Odds ratio of peripheral translucency between mutant and isogenic WT lines; the open point indicates a day on which no mutant organoid had the trait and 0.5 was added to the counts of each line (Haldane correction). Days on which no organoid from an isogenic line had the trait are not shown. In **c** and **d**, organoids were counted by eye under a bright-field microscope; fused organoids were separated where possible (up to three attempts) and counted as one if they remained fused. Occasional fusion and splitting events between time points may contribute to count variation, including transient increases in retention. In **a**, **c** and **e**, lines connect time points from the same line: red, mutant (heterozygous n.77_78insT, homozygous n.77_78insT and homozygous n.64_65insT); blue, isogenic WT (three lines); grey, anisogenic WT (two lines from unrelated donors). In b, d and f, points and vertical bars show estimates and 95% CIs from comparisons of the three mutant with the three isogenic WT lines (Methods); grey bands show ± the largest pairwise difference between the three WT donors, with the three isogenic WT lines averaged for the isogenic donor, as an indication of variability between donors; dashed lines indicate no difference. Shading and dotted vertical lines mark the culture phases: neural induction (DIV 1–5), progenitor expansion (DIV 6–24), maturation (DIV 25–42) and maintenance (DIV 43 onwards).

To determine whether developmental abnormalities persisted despite the apparent later-stage phenotypic convergence, we performed single cell RNA-seq (scRNA-seq) of DIV 101 brain organoids from the eight lines, resolving 88,789 cells into 14 populations representing neural progenitor cells, mature and differentiating neurons, and interneuron populations (**Fig. 5a, Extended Data Fig. 6a**). Mutant organoids exhibited a significant depletion of C7 and C11 neuronal populations, which expressed Purkinje- and granule-associated gene signatures, respectively, together with an enrichment of neuronal and neural progenitor populations of unresolved identity, exceeding the variation observed between WT donor lines (**Fig. 5b,c**). Differential expression analysis identified hundreds of differentially expressed genes across multiple cell populations (**Fig. 5d**, **Supplementary Table 15**). Among the most recurrent changes were upregulation of *MAGEA4* and *MAGEA12* in 11 and 13 populations, respectively, and downregulation of the KRAB-domain zinc finger genes *ZNF667* and *ZFP28* in 11 and 12 populations, respectively (**Fig. 5e, Extended Data Fig. 6b**). Thus, despite the apparent recovery at later stages of development, mutant organoids retained abnormalities in both cellular composition and gene expression. Of the DEGs identified in 2D cultures, four in iPSCs, none in NSCs and 328 in neurons were concordantly dysregulated in at least one organoid cell population. Notably, *ZFP28* and *ZNF667* were downregulated in iPSCs and in nearly all organoid cell populations (**Supplementary Tables 16 and 17**).

**Fig. 5.**
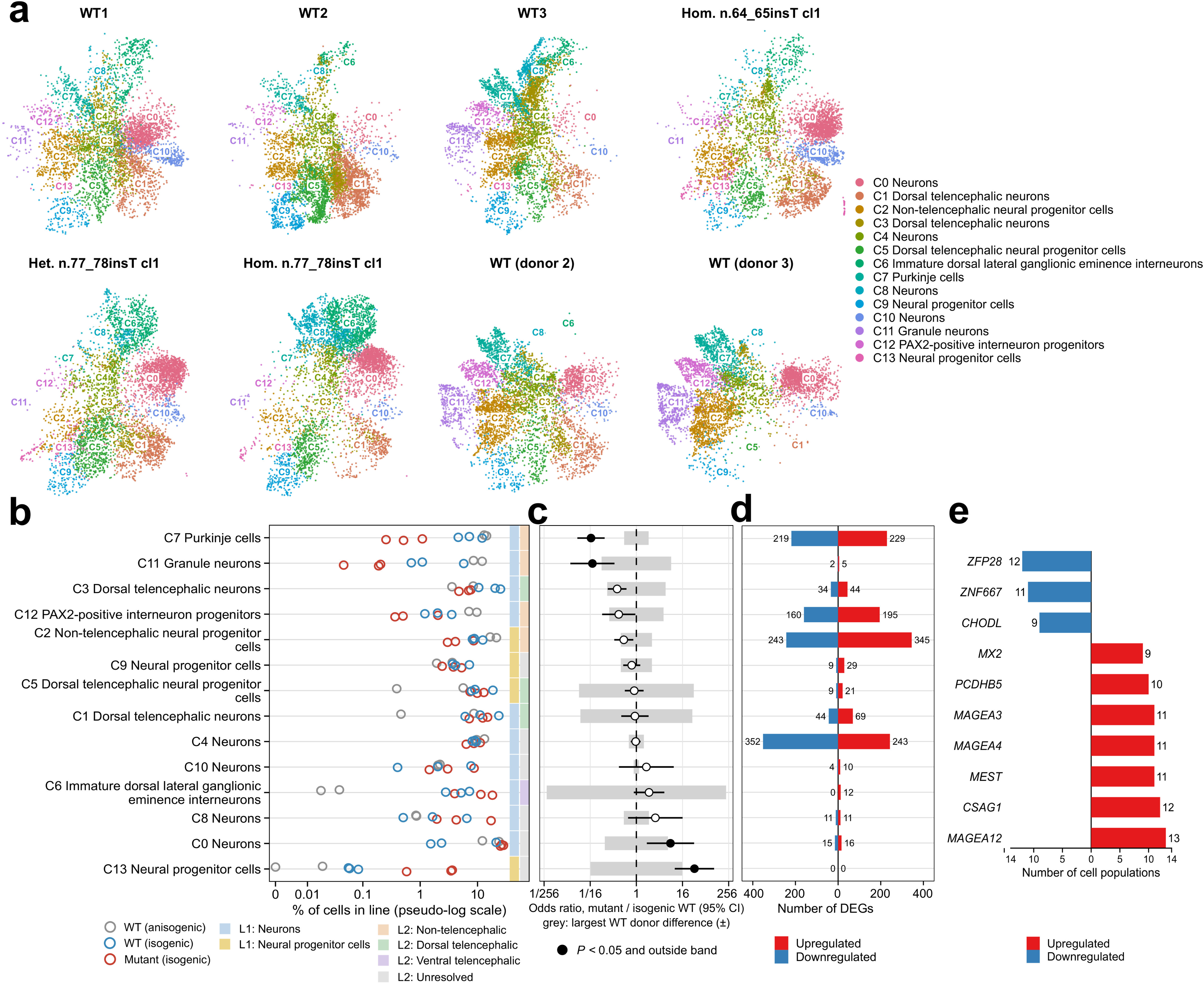
Altered cellular composition and gene expression in *RNU4-2* mutant brain organoids. **a**, Uniform manifold approximation and projection (UMAP) of scRNA-seq profiles from brain organoids, coloured by cluster identity. For visualization, cells from each organoid were downsampled to the cell count of the organoid with the fewest cells. **b**, Percentage of cells assigned to each cluster in each line: anisogenic WT lines (grey), isogenic WT lines (blue) and isogenic mutant lines (red). The axis is logarithmic above 0.01% and linear below, so that lines with no cells in a cluster are shown at 0. Coloured bars indicate cellular annotations. **c**, Odds ratio for membership of each cluster in mutant versus isogenic WT organoids, with 95% confidence interval, from a logistic mixed model with a random intercept for line (three mutant versus three isogenic WT lines). Grey bars span ± the largest pairwise difference between the three WT donors on the same scale. Filled circles indicate clusters for which *P*<0.05 and the estimate lies outside this range. **d**, Numbers of differentially expressed genes between mutant and isogenic WT organoids within each cluster, with blue and red bars indicating downregulated and upregulated genes, respectively. **e**, Genes differentially expressed in the same direction in more than half of the cellular populations, ranked by the number of populations in which they are significantly upregulated (red) or downregulated (blue).

As defects in glycolysis and oxidative phosphorylation have been associated with NDDs^28,29^, we profiled glycolytic and respiratory function in mutant and WT organoids at DIV 100 (**Extended Data Fig. 7**). Citrate synthase activity (a proxy for mitochondrial content), basal and compensatory glycolytic proton efflux, and basal and ATP-linked oxygen consumption did not differ significantly between mutant and isogenic WT organoids, and none of the differences exceeded the largest difference between WT donors. These findings indicate that global glycolytic and mitochondrial function is largely preserved in mutant organoids. However, given the cellular heterogeneity of the organoids, this does not preclude metabolic abnormalities restricted to specific cell populations.

### Mutant cells have altered nuclear speckle organisation

We investigated whether U4-2 dysfunction might also affect higher-order nuclear organisation, including nuclear compartments involved in RNA processing. In particular, we examined the integrity of Cajal bodies and nuclear speckles, which act sequentially in snRNP assembly and trafficking, respectively^30^. These analyses were performed in NSCs, where only a single gene was differentially expressed and cell cycle profiles were comparable between mutant and WT cells (**Extended Data Fig. 8)**, thereby minimising potential confounding effects of the delayed neuronal maturation observed in mutant cultures.

Cajal body integrity depends on ongoing U snRNP biogenesis, as disruption of this process leads to the loss of canonical Cajal bodies and dispersal of coilin into smaller nucleoplasmic foci^19^. We therefore quantified coilin-positive Cajal bodies in NSCs. Cajal body area as a fraction of nuclear area (1.03-fold, 95% CI 0.59–1.80, *P*=0.88), Cajal body number (fold change 1.02, 95% CI 0.85–1.23, *P*=0.82), and mean Cajal body size per nucleus (fold change 1.00, 95% CI 0.61–1.64, *P*=0.98) did not differ significantly between mutant and WT NSCs (**Extended Data Fig. 9**), indicating that Cajal body organisation is largely preserved.

We next examined nuclear speckles using the SC35 antibody, which mainly recognises SRRM2, a spliceosome-associated protein that localises to speckles^31^. Speckles are dynamic compartments that store and modify spliceosomal components, including snRNPs, which are continuously exchanged with the nucleoplasm and recruited to active transcription sites^32^. Inhibition of U4 snRNA has previously been associated with enlarged speckles^33^. Across the six mutant NSC lines, speckle area as a fraction of nuclear area was increased 1.55-fold relative to WT (95% CI 1.21–1.99; *P*=1.4×10^-3^; **Fig. 6a,b**), primarily reflecting larger speckles (**Extended Data Fig. 10a,b**). STED imaging of SC35-positive nuclear speckles confirmed the enlargement (**Fig. 6c**).

**Fig. 6.**
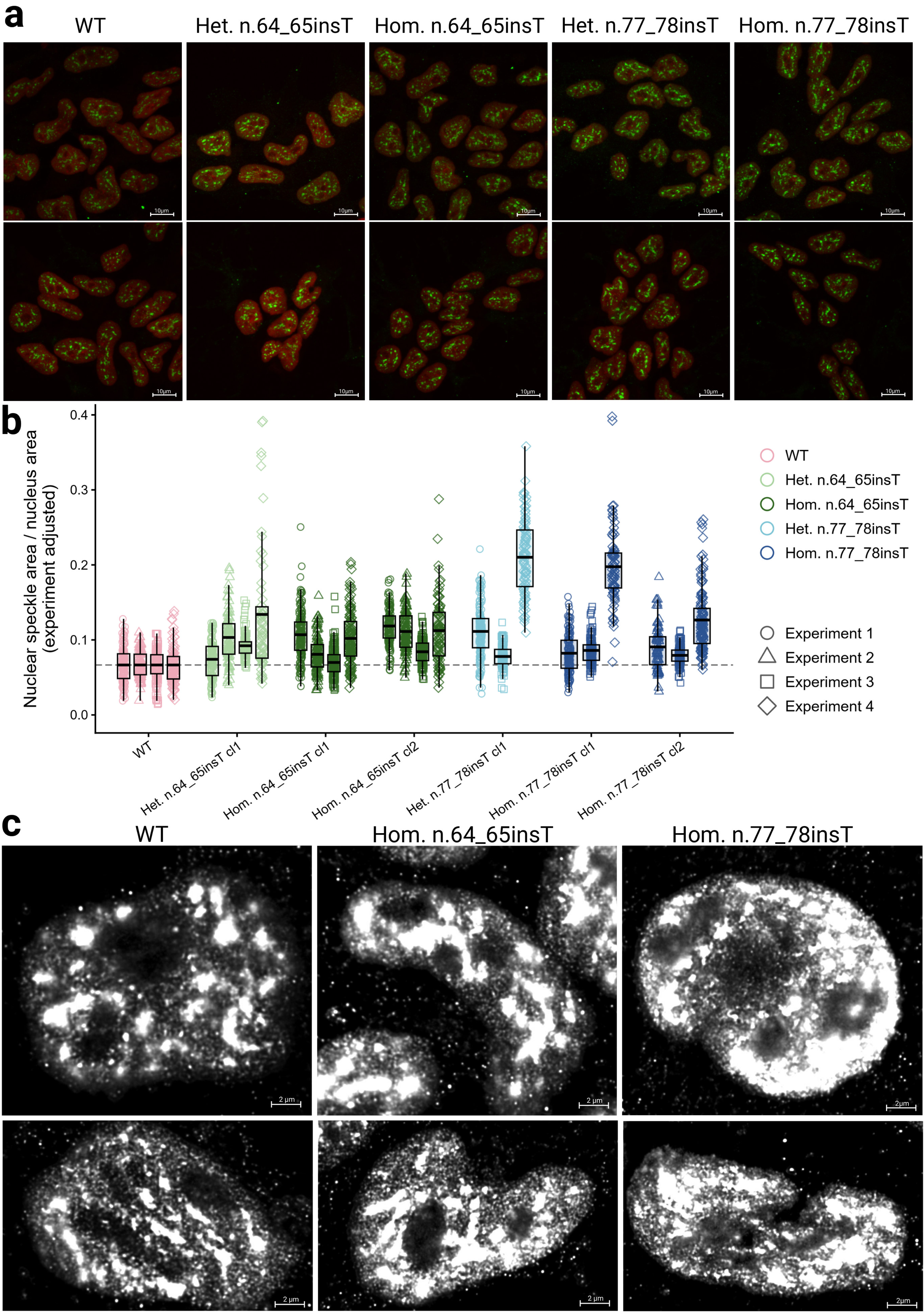
Nuclear speckle enlargement in *RNU4-2* mutant neural stem cells. **a**, Representative immunofluorescence images of SC35-positive nuclear speckles in wild-type (WT) and *RNU4-2* mutant neural stem cells (NSCs). SC35 is shown in green and nuclei (DRAQ5) in red. **b**, Per-nucleus quantification of SC35-positive nuclear speckle area relative to nuclear area in WT and mutant NSCs. Values were normalised to the experiment-specific WT mean and rescaled to the pooled WT mean to retain the original measurement scale. Each point represents an individual nucleus, with symbols indicating independent differentiations. Boxplots show the mean and interquartile range, with whiskers extending to 1.5 times the interquartile range. **c**, Representative stimulated emission depletion (STED) super-resolution microscopy images of nuclear speckles in WT and homozygous n.64_65insT and n.77_78insT NSCs. Scale bars, 10 µm (**a**) and 2 µm (**c**).

We reproduced this finding in NSCs from an independent iPSC donor, in which homozygous n.77_78insT increased mean speckle area 1.19-fold relative to WT (95% CI 1.13–1.25; *P*=4.8×10⁻^3^; **Extended Data Fig. 10c–f**). In cultured skin fibroblasts from an individual with ReNU syndrome carrying n.64_65insT, mean speckle area was increased 1.34-fold relative to a healthy control (95% CI 1.07–1.66; *P*=0.029) (**Extended Data Fig. 10g–j**). Because speckle enlargement was already present in NSCs, a stage at which mutant cells showed minimal transcriptional dysregulation, altered nuclear speckle organisation appears to precede the neuronal maturation defect.

## Discussion

We identified and validated a seven-event splicing signature (spanning *CBFB*, *MTCH1*, *MAP4K4*, *HNRNPH1*, *MADD*, *PSMD4* and *EIF4B*) that accurately distinguishes individuals with ReNU syndrome from controls, correlates with variant location and clinical severity, and retains predictive information in whole blood and iPSC-derived neuronal cells. It includes *MAP4K4*, previously the only gene reported to undergo a shift in splice site selection in three separate cohorts^3,11,16^. All seven events involve altered 5′ splice site selection, but they share no obvious structural or splice site sequence features (**Fig. 1g**, **Supplementary Table 1**), and why these loci respond to *RNU4-2* dysfunction remains unknown. Given that the shifts in splicing are modest and most preserve the reading frame, the signature may be a robust molecular readout of *RNU4-2* dysfunction rather than the principal pathophysiological mechanism. It is possible that events introducing premature termination codons are selectively underrepresented because transcripts destined for nonsense-mediated decay are depleted, leading to preferential detection of splice isoforms that retain an intact open reading frame. Nevertheless, the signature’s reproducibility across tissues and its correlation with clinical severity suggest potential utility as a biomarker of *RNU4-2* dysfunction and as an adjunct for functional variant interpretation. Recently, two separate variant location-specific splicing signatures for ReNU syndrome were described in a preprint^34^. Because the cases used to evaluate the signatures had contributed to candidate event selection, neither signature’s sensitivity was strictly assessed out of sample. To date, no splicing signature has been reported for recessive *RNU4-2* variants^5^ or for variants in other major spliceosomal snRNA genes (*RNU2-2*, *RNU5A-1*, *RNU5B-1*, *RNU6-1* and *RNU6-9*)^4,6,8,10,11^, although these studies included few cases.

We next asked whether pathogenic *RNU4-2* variants affect neuronal development in ways not captured by splicing analyses. Knockdown of U4 snRNP alters RNA polymerase II elongation and promotes premature intronic cleavage and polyadenylation, indicating that U4 contributes to the coordination of transcription and RNA processing beyond its established role in splice site selection^35^. In our models, the transcriptional consequences of *RNU4-2* dysfunction were stage-dependent: mutant iPSCs and NSCs had only 16 and one differentially expressed genes, respectively, whereas mutant neurons had 2,649. These changes, involving nucleosome organisation, DNA replication and metabolism and RNA splicing were not readily explained by neuronal immaturity alone. In organoids, the number of differentially expressed genes within the 14 cell clusters ranged from none to 595 genes, showing large variability in transcriptional consequences between cell lineages and differentiation states.

Thirty percent of ReNU syndrome affected individuals have microcephaly at birth and an additional 40% develop it postnatally^12,36^. We found early reduced mutant organoid growth and survival as in other microcephaly-related brain organoid models^37^; together with few differentially expressed genes among mutant NSCs these findings suggest neural progenitor-related vulnerability, a common finding in primary microcephaly^38^. However, NSC-to-progenitors and progenitors-to-neurons transitions were not evaluated here and progenitor subpopulations in mature organoids were mostly within limits of inter-donor variability. The presence of neuronal populations expressing non-cortical transcriptional programmes across all donor lines is consistent with the incomplete regional specification previously reported in brain organoid models^39,40^. Notably, the reduced abundance of Purkinje cells and granule neurons in mutant organoids beyond inter-donor variability suggests a particular vulnerability of cerebellar neuronal populations to *RNU4-2* dysfunction. Interestingly, cerebellar atrophy has been reported in individuals with biallelic *RNU4-2* variants^5^, and cerebellar vermian dysgenesis was recently identified in approximately one-third of individuals with ReNU syndrome^36^. Together with the delayed neuronal maturation observed in monolayer cultures and the early growth deficit in organoids, these findings suggest that disturbances in RNA-processing homeostasis caused by *RNU4-2* dysfunction manifest differently across developmental stages and cell types. Although transcriptional abnormalities became extensive during neuronal differentiation and were detected across multiple organoid populations, the affected genes showed limited overlap, indicating disruption of context-specific gene regulatory programmes rather than a common downstream transcriptional response.

Nuclear speckle enlargement also points to altered nuclear RNA-processing organisation as an early consequence of *RNU4-2* dysfunction. SC35-positive speckles were enlarged in mutant NSCs, including in an independent genetic background, and this phenotype was recapitulated in patient fibroblasts. The speckle phenotype was already present in NSCs, despite the detection of only a single differentially expressed gene and the absence of widespread splicing abnormalities. Once regarded mainly as storage sites for splicing factors, nuclear speckles are now understood to be hubs that concentrate factors involved in transcription and co-transcriptional RNA processing^41–43^, and their morphology responds to transcriptional state: inhibition of RNA polymerase II transcription causes splicing factors and phosphorylated polymerase to accumulate in enlarged speckles, while pharmacological inhibition of the spliceosome subunit SF3b causes an accumulation of unspliced transcripts within enlarged speckles. Most of these transcripts remain nuclear, although a small fraction escapes to the cytoplasm, where they are efficiently removed by nonsense-mediated decay (NMD)^44^. Nuclear speckles have also been implicated in genome maintenance, notably R-loop resolution and efficient double-strand break repair^45^. Their altered morphology in mutant cells identifies disturbed nuclear RNA-processing organisation as an early consequence of *RNU4-2* dysfunction, although whether speckle remodelling is itself pathophysiological or reflects an adaptive response remains unresolved. Notably, a recent study linked activity-dependent nuclear speckle remodelling to neuronal network function, further supporting the idea that alterations in speckle organisation may have functional consequences for neuronal homeostasis^46^. In contrast, Cajal body morphology was largely preserved, arguing against a generalised disruption of nuclear bodies or severe impairment of snRNP biogenesis^19,21^.

The strong developmental dependence of the phenotype may explain why disruption of a ubiquitously expressed snRNA produces a disorder that is predominantly neurodevelopmental. Mutant cells established iPSC and NSC transcriptional states with relatively little disturbance, whereas the transition towards neurons exposed a substantial defect. Tissue-selective phenotypes are well established among disorders of core RNA-processing factors^47^, suggesting that particular developmental transitions may be especially sensitive to modest perturbations of RNA-processing capacity. In ReNU syndrome, neuronal maturation may represent such a vulnerable transition, requiring coordinated transcriptional and RNA-processing programmes that become increasingly difficult to maintain in the presence of dysfunctional *RNU4-2*.

Our findings therefore support a model in which pathogenic *RNU4-2* variants perturb nuclear RNA-processing homeostasis without causing generalised spliceosomal failure. Altered nuclear speckle organisation precedes extensive transcriptional abnormalities, which become most apparent during neuronal differentiation as delayed acquisition of the mature neuronal state. Defining how *RNU4-2* dysfunction alters the coupling between transcription and RNA processing will be important for establishing how this early nuclear phenotype ultimately disrupts human neuronal development.

## Methods

### Ethics

Participants of the 100KGP and the GMS were enrolled in the NGRL under a protocol approved by the East of England–Cambridge Central Research Ethics Committee (ref. 20/EE/0035). Access to previously published lymphocyte RNA-seq data^11^ was authorised by the responsible Data Access Committee (EGAC50000000542), and the data were analysed in accordance with the applicable data access agreement and permitted research purposes. Participants were recruited into the PMGRC (Pediatric Mendelian Genomics Research Center) research project as part of the GREGoR (Genomics Research to Elucidate the Genetics of Rare diseases) Consortium. All work was done under Institutional Review Board (IRB) protocols Pro00015852 at Children’s National Hospital and #4469 at the University of California, Irvine. Informed consent was obtained from all participants. The Ethics Committee of University Hospitals Leuven approved genetic and experimental studies of a pedigree enrolled to the NBR in Belgium (ML3580/S50025 and S63666), the generation and mutagenesis of iPSC lines (S55636) and storage of cell lines (S64368).

### Derivation of a splicing biomarker of ReNU syndrome

We developed a procedure for prefiltering splicing events, selecting variables and fitting logistic regression models. We assessed its performance out of sample in the data of Nava et al.^11^ comprising 19 individuals with ReNU syndrome (13 with severe and 6 with mild presentations) and 21 controls with other neurodevelopmental disorders, by leave-one-out cross-validation (LOOCV). After LOOCV, we applied the procedure once to all 40 individuals and fixed the resulting models, which differed in the number of events included, together with the parameters needed to apply them elsewhere. We then applied these models, without refitting, to (i) whole-blood RNA-seq data from the NGRL, (ii) whole-blood RNA-seq data from the UCI-GREGoR, (iii) the iPSC data, (iv) the NSC data and (v) the neuron data.

We identified 173,499 distinct splicing events in the full Nava et al. data using rMATS-turbo (v.4.3.0)^48^ with arguments “--novelSS”, “--variable-read-length”, “--anchorLength 1” and “--allow-clipping”. For each sample *i* and event *j*, we obtained the inclusion junction counts (IJC) *y_ij_*, the skipping junction counts (SJC) *n_ij_* − *y_ij_*, and the percent-spliced-in value (PSI), which we used for visualisation. Before variable selection, we prefiltered events to obtain a candidate set that was small enough for model fitting and enriched for events plausibly informative for prediction. It first retained events in genes with median expression >1 TPM in at least 95% of GTEx tissues^49^ and with an absolute difference in mean PSI between cases and controls >0.03 and a median *n_ij_* over samples ≥10. To limit the influence of observations supported by few reads, we replaced each proportion *y_ij_*/*n_ij_* with *q̃_ij_* = (*y_ij_* + *cμ̂_j_*)/(*n_ij_* + *c*), its posterior mean under a binomial likelihood and a *Beta*(*cμ̂_j_*, *c*(*1* − *μ̂_j_*)) prior. We set *μ̂_j_* to the mean of *y_ij_*/*n_ij_* over samples with *n_ij_* > *0*, and *c* to the median, over the prefiltered events, of the sum of the maximum likelihood estimates of the parameters of a beta-binomial distribution fitted to the counts of event *j*. Note that *c* determined the strength of shrinkage, with observations having *n_ij_* = *c* being weighted equally between *y_ij_* /*n_ij_* and *μ̂_j_*. Values of *logit q̃_ij_* were standardised for each event and capped at ±6, giving *z_ij_*. The capping ensured that a large deviation at a single event, for example due to a rare variant affecting that event in one individual, would not dominate the biomarker score. Events with no reads in a target dataset, or with *μ̂_j_* equal to 0 or 1, were assigned a standardised value of 0.

Within each of the 40 folds, we fitted a logistic ridge regression model using the glmnet package, with the penalty parameter optimised by inner LOOCV. Events were ranked by the absolute size of the corresponding regression coefficients. Because events in the same gene can share junction reads and be highly correlated, we retained only the event with the largest absolute regression coefficient in each gene. For each *k* = *1*, … ,*20*, we re-estimated the coefficients of the *k* highest-ranked events by ridge regression excluding all other events, with the penalty parameter again optimised by inner LOOCV. All steps (prefiltering, estimation of *c*, shrinkage, standardisation, event selection and model fitting) were carried out within each fold using the training samples only. The left-out sample was transformed using the training parameters (*μ̂_j_*, *c*, mean and standard deviation) and scored by its predicted log-odds, 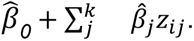 For each *k*, we reported the area under the receiver operating characteristic curve (AUC) and the difference between the mean predicted log-odds of cases and controls. Stability was measured as the mean proportion of the top k events identified in a fit to all 40 samples that were selected among the top k events in each fold. To assess whether the signal was concentrated in few events, cross-validation was repeated after removing from the candidate set all events in genes corresponding to the l=1,…,20 top-ranked events in a fit to all 40 samples, as an initial prefiltering step. For each *k* = *1*, … ,*20*, the final model was fitted to all 40 training samples and exported so it could be applied to additional datasets. The export comprised the intercept, *c* = *45* and, for each selected event, its regression coefficient and the mean and standard deviation of *logit q̃_ij_* in each of cases and controls, which were used to account for the case fraction in a given target dataset (see below). In each target dataset, *μ̂_j_* and the standardisation parameters were computed without labels.

To account for target datasets having different case fractions from the training dataset, we applied the following adjustment. In the training data, let *μ_0j_*, *σ_0j_* and *μ_1j_*, *σ_1j_* be the mean and standard deviation of *logit q̃_ij_* in controls and cases, *Δ_j_* = *μ_1j_* − *μ_0j_*, and *τ* = *19*/*40* the case fraction. For a hypothetical dataset with case fraction *π*, in which cases and controls had the same distributions of *logit q̃_ij_* as in the training data, the overall mean and standard deviation would be:

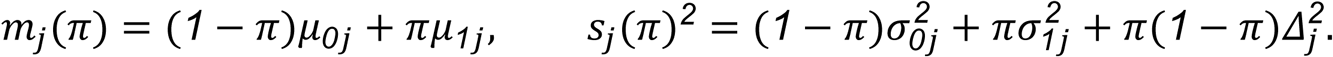

The model was fitted to values standardised by *m_j_*(*τ*) and *s_j_*(*τ*) in a dataset with case fraction *τ*, giving coefficients *β̂_j_* and intercept *β̂_0_*. For a target dataset with case fraction *π*, standardised by its own mean and standard deviation, we used

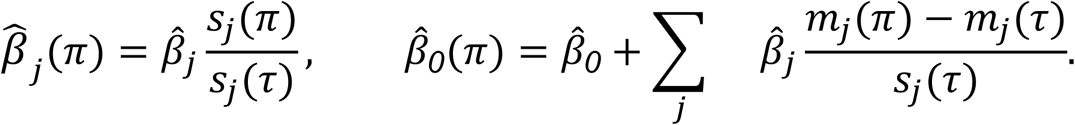

Samples in the target dataset were then scored as *β̂_0_*(*π*) + ∑*_j_ β̂_j_*(*π*)*z_ij_*, with *z_ij_* standardised and capped within that dataset. Computing *π* requires only the number of cases in the target dataset, not the labels of individual samples. The NGRL data comprised 10 individuals with ReNU syndrome and 7,489 individuals with other rare diseases spread across two batches after QC (see below). Each batch was treated as a separate target dataset, where we used *π* = *4*/*5201* for batch 1 and *π* = *6*/*2298* for batch 2.

Because individuals with ReNU syndrome (such as those used in training) are heterozygous, homozygous samples in the cell data were excluded when computing *μ̂_j_* (the standardisation parameters) and *π* (the fraction of heterozygous samples among WT and heterozygous samples). We therefore used *π* = *1*/*4*, *π* = *3*/*7* and *π* = *2*/*6* in the iPSC, NSC and neuron data, respectively. For each event, the values *y_ij_*/*n_ij_* of homozygous samples were shrunk towards *μ̂_j_*, transformed, standardised (with the parameters used for the other samples) and capped. The homozygous samples were then scored using the same adjusted model as other samples.

### Differential splicing analysis in cell data

Differential splicing was analysed using rMATS-turbo (v.4.3.0)^48^ with arguments “--novelSS”, “--variable-read-length”, “--anchorLength 1” and “--allow-clipping”. Differentially spliced events were identified using thresholds FDR<0.05 and mean read coverage >7. Analyses were performed separately for each cell type, and events significant across cell types were assessed for concordance in the direction of their PSI change. Spliced reads were extracted from STAR alignments and classified according to whether their donor and acceptor splice sites were annotated in Ensembl release 104 and considered canonical if present in the canonical transcript of the gene. Each category was expressed as a proportion of all spliced reads.

### QC of NGRL data

We filtered out samples with ≤65% of RNA fragments longer than 200 bases (measured by an Agilent TapeStation 4200), a total read count outside the range 108–592 M, a genome mapping rate <0.85 or a high-quality read rate <0.85 (where reads were considered high quality if they aligned as proper pairs, had fewer than 7 mismatches and had a mapping quality ≥60).

### Mutagenesis of iPSC lines

A1ATD1 and QOLG1 human induced pluripotent stem cell (iPSC) lines were obtained from the Cambridge Biomedical Research Centre iPSC Core Facility and the Human Induced Pluripotent Stem Cell Initiative (HipSci), respectively. The pathogenic *RNU4-2* variants n.64_65insT and n.77_78insT were introduced by CRISPR–Cas9-mediated homology-directed repair. Alt-R CRISPR–Cas9 crRNA and tracrRNA (Integrated DNA Technologies (IDT)) were annealed for 5 min at 95 °C and cooled to room temperature, and 2 µl of the resulting duplex was complexed with 2 µl Alt-R S.p. HiFi Cas9 Nuclease V3 for 20 min at room temperature. Approximately 1 × 10^6^ iPSCs were dissociated to a single-cell suspension using Accutase (Merck, SCR005), pelleted at 300g for 4 min and resuspended in 20 µl P3 nucleofection solution from the P3 Primary Cell 4D-Nucleofector X Kit S (Lonza, V4XP-3032). The ribonucleoprotein complex was supplemented with 1 µl Alt-R Cas9 Electroporation Enhancer and 1 µl variant-specific single-stranded donor oligonucleotide and introduced into cells using a 4D-Nucleofector with program CA-137. Cells were recovered on Geltrex-coated plates in mTeSR Plus supplemented with CloneR2 (STEMCELL Technologies, 100-0691) and Alt-R HDR Enhancer. The same crRNA was used for both variants: 5′-/AltR1/rArArGrUrCrGrUrCrArUrGrGrCrGrGrGrGrUrArU/AltR2/-3′. The single-stranded donor oligonucleotides were 5′-/Alt-R-HDR1/TTGCCAATGCCGACTATATTTCAAGTCGTCATGGCGGGGTATTGGGAAAAGTTTTACAATTAGCAATAATCGCGCCTCGGATAAACCTCATTGGCT/Alt-R-HDR2/-3′ for n.64_65insT and 5′-/Alt-R-HDR1/ATTGCCAATGCCGACTATATTTCAAGTCGTCATGGCGGGGTATATGGGAAAAGTTTTCAATTAGCAATAATCGCGCCTCGGATA/Alt-R-HDR2/-3′ for n.77_78insT. Following recovery, edited cells were dissociated to single cells and plated at low density for clonal isolation. Individual colonies were manually picked, expanded and genotyped by PCR and Sanger sequencing. For n.64_65insT, clones were additionally prescreened by PCR followed by HpyCH4V restriction digestion and electrophoresis on 3% agarose gels. The *RNU4-2* genotype of selected clones was confirmed by repeat Sanger sequencing. Owing to the high sequence similarity between *RNU4-2* and *RNU4-1*, the homologous *RNU4-1* locus was also amplified and Sanger sequenced to assess potential off-target editing.

### Neuronal differentiation of iPSCs and RNA extraction

iPSCs were differentiated into NSCs using PSC neural induction medium (Thermofisher) over 7 days (**Fig. 2**, **Extended Data Fig. 2a**). These NSCs were passaged twice before being frozen in PSC Neural Expansion Medium (Thermofisher) supplemented with 10% DMSO or seeded for further differentiation. NSCs were differentiated into neurons starting from seeding (0.5-1)×10^5^ NSC cells/mL into Monolayer-Derived NSC Differentiation Medium (Thermofisher) supplemented with 20 ng/mL Glial Cell Line-Derived Neurotrophic Factor (GDNF) and Brain-Derived Neurotrophic Factor (BDNF) for a total of 25 days. Total RNA extraction was performed for WT, heterozygous and homozygous cultures of iPSCs, NSCs and neurons. To obtain neuronal transcriptomes largely free from variability in culture composition, neurons were sorted for RNA-seq on forward- and side-scatter properties using an MA900 cell sorter (Sony) (**Extended Data Fig. 2c**). RT-qPCR of the sorted fractions confirmed that the sorted population had higher expression of *MAP2*, *PAX6* and *DCX* and lower expression of *NES*, whereas the remaining population had lower expression of the neuronal markers and was enriched for 7-AAD-positive cells (**Extended Data Fig. 2d**).

### Quantitative real-time PCR and cell cycle analysis

RNA was extracted as described^50^. cDNA was made using a random hexamer primer (Invitrogen, 92008). Expression was measured with Sybr Green quantitative real-time polymerase chain reaction (qRT-PCR) using the QuantStudio 3 real-time PCR system (Applied Biosystems) and quantified relative to *GAPDH* (ΔΔCt) in arbitrary units^51^. The following primer sets were used: GAPDH-F:TGGTATCGTGGAAGGACTCATGAC, GAPDH-R: ATGCCAGTGAGCTTCCCGTTCAGC, NES-F: GCGGGCTACTGAAAAGTTCC, NES-R: TCCTAGGGAATTGCAGCTCC, MAP2-F: CCTTCCTCCATTCTCCCTCC, MAP2-R: TCCTGGGATAGCTAGGGGTT, PAX6-F: AATAACCTGCCTATGCAACCC, PAX6-R:AACTTGAACTGGAACTGACACAC, DCX-F: ATTGCCTGTGGTCCTGAAAA and DCX-R: CATAGGACCAGGGCTCTTGG. Cell cycle analysis was performed as described previously^52^.

### Fibroblast cultures

Primary human skin fibroblasts were established from punch biopsies and cultured as previously described^53^. Fibroblasts were used in immunostainings for SC-35 and nuclei (DRAQ5).

### Modelling nuclear compartments

The fraction of nuclear area occupied by nuclear speckles or Cajal bodies, their number per nucleus and their mean individual area per nucleus were log-transformed and averaged over the nuclei of each line in each experiment. To estimate an overall mutant effect across lines, these means were analysed using a linear mixed model with fixed effects of mutant status and experiment and a random effect of line. When only two lines were compared, line was included as a fixed effect and the model was fitted by least squares. Fold changes were estimated by exponentiating the corresponding effects.

### Generation of brain organoids

Human brain organoids were generated from three *RNU4-2* mutant iPSC lines (heterozygous n.77_78insT, homozygous n.77_78insT and homozygous n.64_65insT) and three isogenic WT lines derived from the same donor, together with two WT lines from unrelated donors (anisogenic WT) to gauge variability between donors, using an AggreWell-based aggregation method^24^. Dermal fibroblasts-derived anisogenic WT iPSCs from healthy individuals were previously validated for pluripotency (Coriell Institute GM05400, GM05381)^54^. Briefly, once iPSC colonies reached 80–90% confluency, cells were dissociated into single-cell suspension using Accutase (BioLegend). Cells were seeded at 2.5 × 10⁶ cells/mL into AggreWell 800 plates (STEMCELL Technologies) pre-treated with Anti-Adherence Rinsing Solution (STEMCELL Technologies) and equilibrated with mTeSR Plus (STEMCELL Technologies) supplemented with 10 µM ROCK inhibitor (Y-27632, Selleck Chemicals). The following day, spheroids were dislodged and transferred to ultra-low attachment 10 cm culture dishes. From days 1–5 (neural induction phase), spheroids were cultured in neural induction media (DMEM/F12 (Gibco) supplemented with 20% KnockOut Serum Replacement (Thermofisher), 1% Non-essential Amino acids (Thermofisher), 0.5% GlutaMAX (ThermoFisher), 1% Antibiotic-Antimycotic (Gibco), and 0.1 mM 2-mercaptoethanol (Sigma)) containing 5 µM Dorsomorphin (Sigma), 10 µM SB-431542 (Selleck Chemicals), and 20 ng/mL FGF2 (R&D Systems) for dual-SMAD inhibition and dorsal forebrain patterning. Medium was changed daily. On day 6, neural induction media was replaced with neural media (Neurobasal-A (Thermofisher), 2% B-27 supplement without vitamin A (Thermofisher), 1% GlutaMAX, 1% Antibiotic-Antimycotic) supplemented with EGF (20 ng/mL; R&D Systems) and FGF2 (20 ng/mL). Media was changed daily through day 15 and every other day from days 16–24. From days 25–43, EGF and FGF2 were replaced with BDNF (20 ng/mL; Peprotech) and NT-3 (20 ng/mL; R&D Systems) to promote neuronal differentiation, with media changes every other day. From day 43 onwards, organoids maintained in unsupplemented neural media changed every 3–4 days until experimental collection timepoints.

### Growth, retention and morphology of brain organoids

At 12 time points between DIV 4 and DIV 97, approximately 10 organoids per plate were imaged at ×4 magnification by bright-field microscopy (EVOS XL Core, Thermo Fisher), across all plates of each line, and the area of each organoid was measured from the images using Fiji/ImageJ (version 2.16.0/1.54r). Images were converted to 8-bit grayscale, smoothed with a Gaussian blur (σ = 10 pixels), and thresholded using the default auto-threshold algorithm to generate a binary mask; where automatic thresholding was insufficient, the threshold was adjusted manually; watershed segmentation was applied to separate touching organoids; organoids were detected by the Analyze Particles function; objects touching the image edge were excluded. Each image was reviewed manually: spurious detections were removed, missed organoids added, and also scored, blinded to genotype, for the presence or absence of peripheral translucency, cysts, shedding, and appendages^27,55^. Because organoids float freely, different organoids may have been imaged at different time points, and each time point was analysed separately. The number of organoids in culture for each line was counted by eye under a bright-field microscope at DIV 10, 23, 35, 56, 71, 84 and 97, after separating fused organoids where possible; organoids that remained fused were counted as one, and counts were taken before any harvesting on the same day. Organoids were not counted before DIV 10. Between DIV 10 and DIV 97, 3–13% of the organoids counted at DIV 10 were harvested or otherwise removed per line, proportionally more from WT than from mutant lines, and counts were adjusted for these removals.

In all analyses, lines were treated as the unit of replication, and the three mutant lines were compared with the three isogenic WT lines. For the organoid area, we computed the mean log area of each line on each day and compared mutant and WT lines with a two-sample *t*-test (4 degrees of freedom), reporting the ratio of geometric mean areas with its 95% CI. For organoid retention, we computed for each line the weekly log retention, log(N_t_/N_s_) × 7/(t − s), between counts N_s_ and N_t_ at days s and t, over the non-overlapping intervals DIV 10–35, 35–71 and 71–97, and compared mutant and WT lines in the same way, reporting the ratio of weekly retention. For peripheral translucency, the number of organoids with the trait in each line was analysed on each day with a quasi-binomial generalised linear model with mutant status as the covariate. The dispersion parameter was estimated from the variation between lines and constrained to be at least 1, and CIs and *P*-values for the odds ratio were based on the t distribution with 4 degrees of freedom. On days when no organoids in one group showed the trait, 0.5 was added to the counts of each line (Haldane correction), and days on which no organoid from an isogenic line showed the trait were not analysed.

To place mutant effects in the context of WT variability between donors, we computed for each day the largest pairwise difference between the three WT donors, using the mean of the three isogenic WT lines for the isogenic donor. Differences were computed on the same scale as the corresponding effect: log area, log weekly retention, or empirical log-odds of translucency, log[(x+0.5)/(n−x+0.5)] for x of n organoids. This difference is shown in the figure as a band of ± that value around a ratio of 1. Analyses were performed in R (version 4.6.1).

### Seahorse cellular respirometry

Cellular respiration was assayed using the XFe96 Analyzer (Agilent Technologies, Santa Clara, CA) and the XF Cell Mito Stress Test kit (Agilent Technologies) as previously described^56^. Brain organoids were cut into four pieces and plated individually onto poly-D-lysine-coated spheroid microplates (Agilent Technologies). The assay was performed 1 hour after plating. Prior to the assay, standard culture media was replaced with XF DMEM supplemented with 10 mM glucose, 1 mM pyruvate, and 2 mM glutamine. Oligomycin (2.5 µM), carbonyl cyanide p-trifluoromethoxyphenylhydrazone (FCCP) (2 µM), and rotenone/antimycin A (500 nM each) were administered sequentially to each well; the oligomycin measurement period was extended to 2 hours to ensure sufficient penetration into the organoid tissue. Oxygen concentration and extracellular pH were measured before and after each injection. Proton efflux rate (PER) was calculated by multiplying the rate of change in pH (extracellular acidification rate, ECAR) at each time point by the buffering capacity of the medium and plate volume^57^. At least three organoids per line were assayed. Following the last measurement, organoids were lysed with 10 mM Tris-HCl and 0.3% Triton X-100. Protein concentration was determined using the Pierce BCA Protein Assay Kit (Thermo Fisher Scientific, Waltham, MA). Oxygen consumption rate (OCR) and PER readouts were normalised to protein concentration, proxy for cellular mass.

Citrate synthase (CS) activity (abundance) was used as a proxy for mitochondrial content. Lysates were incubated with acetyl-CoA (Millipore Sigma, Burlington, MA, USA), oxaloacetate, and 5,5′-dithiobis-(2-nitrobenzoate) (DTNB) (Millipore Sigma, Burlington, MA, USA). CoA-SH generated by the condensation of acetyl-CoA and oxaloacetic acid by CS to citric acid rapidly cleaves DTNB (colourless) to TNB-, which rapidly ionizes to TNB2- (yellow). Condensation of acetyl-CoA and oxaloacetic acid by CS was assayed via spectrophotometric measurement of TNB2- at 411 nm over 15 min using VANTAstar (BMG LABTECH GmbH, Ortenberg, Germany) reader.

Lines were treated as the unit of replication, and the three RNU4-2 mutant lines were compared with the three isogenic WT lines. For each parameter, the geometric mean across wells was computed per line, and mutant and WT lines were compared by linear regression of log geometric means on mutant status (4 degrees of freedom), reporting the ratio of mutant to WT geometric means with its 95% CI. To place mutant effects in the context of WT variability between donors, the largest pairwise difference between the three WT donor means was computed on the log scale.

### Bulk RNA-seq and data analysis

iPSC, NSC and sorted-neuronal samples were RNA sequenced by Macrogen Europe. Sample quality control was performed using a 2200 TapeStation (Agilent), and libraries were prepared using Illumina TruSeq Stranded Total RNA with Ribo-Zero Gold kits. Paired-end sequencing was performed on a NovaSeq X platform (100-bp paired-end reads; approximately 60 million reads, or 30 million read pairs, per sample). Reads were adapter- and quality-trimmed using Trim Galore (v0.6.11). Trimmed reads were aligned to the human reference genome using STAR (v2.7.11b) in two-pass mode with the Ensembl release 104 reference annotation, and transcript abundance was quantified using kallisto (v0.52.0) against an Ensembl release 104 transcriptome excluding non-chromosomal and duplicate transcripts, and summarised to gene-level counts using tximport (v1.38.2).

Differential gene expression analysis was performed using DESeq2 (v1.46.0), retaining genes with a total count ≥10 and including sequencing batch as a covariate where estimable. Genes were required to have nonzero raw counts in at least as many samples as the size of the smaller genotype group within each cell type and were subsequently called differentially expressed after controlling the FDR at 0.05 using the Benjamini–Hochberg method. Gene set enrichment analysis was performed using fgsea (v1.36.2) on genes ranked by the DESeq2 Wald statistic, using GO gene sets from MSigDB (v2026.1.Hs; 15–500 genes; FDR <0.05). A general overview was generated from biological process terms, with redundant terms reduced using collapsePathways and leading-edge overlap filtering. Overrepresentation of genes associated with nervous system development (GO:0007399 and its descendants through *is_a* and *part_of* relationships) among leading-edge genes was assessed using one-sided Fisher’s exact tests. Principal component analysis was performed on variance-stabilized expression values using the 500 most variable genes. To infer transcriptomic developmental stage, partial least-squares (PLS) regression was performed using the pls package (v2.9.0). The model was trained on WT samples using the 50 genes with the highest expression variability to predict differentiation time (days 0, 8 and 25), using five PLS components. Model performance was assessed by leave-one-out cross-validation, with gene selection repeated within each training fold. A final model trained on all WT samples was applied to all samples, and predicted values were calibrated to transcriptional age using the mean WT predictions at days 0, 8 and 25 as reference points. Predicted transcriptional ages were compared between WT and mutant samples within each cell type using two-sided Welch’s *t*-tests.

### scRNA-seq and data analysis

scRNA-seq was performed on brain organoids (DIV 101) derived from three *RNU4-2* mutant iPSC lines (heterozygous n.77_78insT, homozygous n.77_78insT and homozygous n.64_65insT), three isogenic WT lines and two anisogenic WT lines (donors 2 and 3), using the 10x Genomics Chromium Flex platform. The Illumina Novaseq 6000 instrument and S2 100 cycle kit for 28×10×10×90 config were used. Reads from two sequencing runs of the same libraries were processed jointly using Cell Ranger (v10.1.0). Gene-by-cell UMI count matrices were analysed using Scanpy (v1.12.5) and scvi-tools (v1.5.2). Following quality control and exclusion of cells with fewer than 500 detected genes and UMIs, 88,789 cells were retained. Data were integrated using scVI with donor as a covariate, using 3,000 highly variable genes and a 20-dimensional latent representation. Leiden clustering (resolution 0.6) and UMAP visualization were performed using a 15-nearest-neighbour graph, identifying 14 clusters (C0–C13). Clusters were annotated hierarchically by reference mapping to the Human Neural Organoid Cell Atlas (HNOCA)^58^ using scPoli, resolving broad cellular (L1) and regional (L2) identities. Telencephalic L2 clusters (C1, C3, C5 and C6) were further annotated using published cell-type marker signatures from the developing human neocortex^59^ and non-telencephalic L2 clusters (C2, C7, C11 and C12) were further annotated using those of the cerebellum^60^. Cell-type signatures were scored using adjusted neighbourhood scoring (ANS)^61^, using up to 50 marker genes per signature and 100 expression-matched control genes per marker. Cells were assigned to the signature with the highest unique positive score. At each hierarchical level, annotations required agreement of >50% of cells within a cluster; otherwise, the preceding broader annotation was retained. Cluster-specific markers were ranked using the Wilcoxon rank-sum test. Marker expression was quantified as mean log(1 + UMI counts per 10,000), and detection frequency as the percentage of cells with at least one detected UMI.

Cluster abundance was calculated as the proportion of retained cells assigned to each cluster per organoid. Differential gene expression was analysed using edgeR on raw UMI counts aggregated by cluster and organoid. Counts were normalised using trimmed mean of M-values (TMM) normalisation, and negative-binomial generalised linear models were fitted to the three mutant and three isogenic WT lines with mutant status as the explanatory variable. Dispersions were estimated using estimateDisp, and differential expression was assessed using quasi-likelihood *F*-tests (glmQLFit, glmQLFTest; robust = FALSE). Genes were declared differentially expressed between mutant and WT isogenic lines if their *P*-value fell below the Benjamini-Hochberg threshold controlling the FDR at 0.05 and if the absolute log₂ fold change exceeded the largest absolute pairwise log₂ fold change between the three WT donors, with the isogenic donor represented by the mean of the three isogenic lines.

We compared the proportion of cells assigned to each of the 14 clusters between mutant and WT organoids, treating lines as the units of replication. For each cluster we fitted a logistic mixed model to the six isogenic lines. Each cell was classed as belonging or not belonging to the cluster; the model included a fixed effect for mutant status and a random intercept for line, so that variation between lines in excess of binomial sampling was absorbed by the line effect. Models were fitted to per-line cell counts, which gives the same likelihood as a model fitted to individual cells, using lme4 (v2.0.6) in R (v4.6.1). Because only six lines contributed, Wald 95% confidence intervals and *P*-values for the mutant effect were based on the t distribution with 4 degrees of freedom. As for organoid area, retention and morphology, we placed each effect in the context of variation between WT donors: the largest pairwise difference in log-odds between the three WT donors, in which the isogenic donor was represented by the mean empirical log-odds of WT1–3 and empirical log-odds were computed as log((x + 0.5) / (n − x + 0.5)) for x cells of n in the cluster. A cluster was considered altered if the mutant effect was significant (*P*<0.05) and its absolute estimate exceeded this largest difference between WT donors. Recurrent differentially expressed genes were identified by counting the number of clusters in which each gene was significantly upregulated or downregulated.

### Immunostaining

NSCs (second passage) were cultured on Geltrex-coated coverslips, neurons (day 22) on coverslips double-coated with poly-L-ornithine and laminin, and fibroblasts on uncoated coverslips. Cells were then fixed using 4% paraformaldehyde (PFA) in cytoskeleton buffer (0.1M PIPES, 2M glycerol, 1mM EDTA, 1mM MgCl2, 0.2% Triton X-100, pH 6.9) for 10mins at room temperature and permeabilized in 0.2% triton X-100 (Roche) in cytoskeleton buffer for 15mins at room temperature. They were blocked for 30mins at RT with 3% bovine serum albumin (BSA) (Life technologies). Incubation was done with the following primary antibodies overnight at 4°C: rabbit monoclonal Anti-PSD95 mAb (Cell signalling technologies, #3450), mouse monoclonal anti-Synaptophysin (Sigma, S5768), purified mouse anti-SC35 (BD, 556363) and mouse monoclonal anti-coilin (Abcam, ab87913). After washing 5 times with 0.1% triton in PBS, the coverslips were incubated with specific secondary antibodies diluted 1:200 (Alexa Fluor 488 or 568 or 594 or 647 conjugated, Life technologies) and mounted with ProLong Gold Antifade Reagent (Thermofisher). Nuclei were counterstained with DRAQ5 (BioLegend, 424101). The coverslips were analysed using Zeiss Axiovert 100M confocal microscope (Carl Zeiss inc., Gottingen, Germany). Imaging and analysis were performed double blinded using a custom automated pipeline in CellProfiler (v4.2.8). 10 images were analysed per independent differentiation (**Supplementary Table 2**). Nuclear speckle and Cajal body occupancy were measured as the fraction of nuclear area positive for SC35 or Coilin, respectively. The number and mean individual area of nuclear speckles and Cajal bodies were also quantified per nucleus. Stimulated Emission Depletion (STED) microscopy images were recorded on an Abberior STED Expert line (Cell and Tissue Imaging Cluster, CIC, 100x 1.45 NA objective). To reduce optical blurring introduced by the microscope’s point spread function, deconvolution was done using Huygens.

## Data availability

The previously published lymphocyte RNA-seq data^11^ analysed in this study are available through the European Genome-phenome Archive (EGA) under dataset accession EGAD50000001299. Data from the NGRL used in this research are available within the secure Genomics England Research Environment. Access to NGRL data is restricted to adhere to consent requirements and protect participant privacy. Data used in this research include whole-blood RNA-seq data. Access to NGRL data is provided to approved researchers who are members of the Genomics England Research Network, subject to institutional access agreements and research project approval under participant-led governance. For more information on data access, visit: https://www.genomicsengland.co.uk/research. The transcriptome data from the UCI-GREGoR site are available as part of dbGAP phs003047.v5 data release from the GREGoR Consortium (https://gregorconsortium.org/data). Bulk RNA-seq data from iPSCs, NSCs and neurons are available at the European Genome-phenome Archive (EGA) under dataset accession EGAD50000003311.

## Code availability

Further methodological details and code used for data analysis are available at https://github.com/kdewispelaere/RNU4-2_data_analysis.

### Acknowledgements

We gratefully acknowledge the participants of the NGRL, whose contributions made this research possible. Secure access to the NGRL under project ID RR660 was provided by Genomics England, which delivers the NGRL in partnership with NHS England, and is wholly owned by the UK Department of Health and Social Care. The NGRL contains participants’ health data collected by the NHS as part of their care, along with samples and data from their participation in research, for which fully informed consent has been obtained. This includes genomic and clinical data provided through the NHS Genomic Medicine Service, as well as data obtained through research studies, including the 100,000 Genomes Project and the Generation Study, both of which are delivered in partnership with the NHS, and from other research cohorts involving external collaborators. The Wellcome Trust, Cancer Research UK and the Medical Research Council have also funded research infrastructure. The GREGoR Consortium Replication cohort study was supported in part by the National Human Genome Research Institute of the National Institutes of Health grant U01HG011745. K.D.W. was supported by an award from ReNU Syndrome United. K.F. was supported by Katholieke Universiteit (KU) Leuven Special Research Fund (BOF) (C14/23/121) and an Opening the future grant of the Leuven University Fund. K.D.W., Z.B., D.G., T.K., K.F. and E.T. were supported by the National Heart, Lung and Blood Institute of the National Institutes of Health under award number R01HL161365. The content is solely the responsibility of the authors and does not necessarily represent the official views of the National Institutes of Health. K.M. was supported by a research fellowship from the Charity and Sponsorship Foundation Future Biomedicine Foundation (Registration No.: 305959325, Lithuania). The Cell and Tissue Imaging Core at KU Leuven is supported by Fonds voor Wetenschappelijk Onderzoek (FWO) (I001918N).

## Author contributions

K.D.W. performed cell experiments, analysed data and co-wrote the paper. K.M. performed organoid experiments with assistance from Z.B., analysed data and co-wrote the paper. C.T. performed cell experiments. R.S. performed organoid experiments. D.G. analysed NGRL data. C.X., E.C.D., E.V. and S.I.B. generated and analysed GREGoR data. E.M. and T.K. supervised the organoid research. K.F. and E.T. co-wrote the manuscript and jointly supervised the research.

## Extended Data Figure Legends

**Extended Data Fig. 1.**
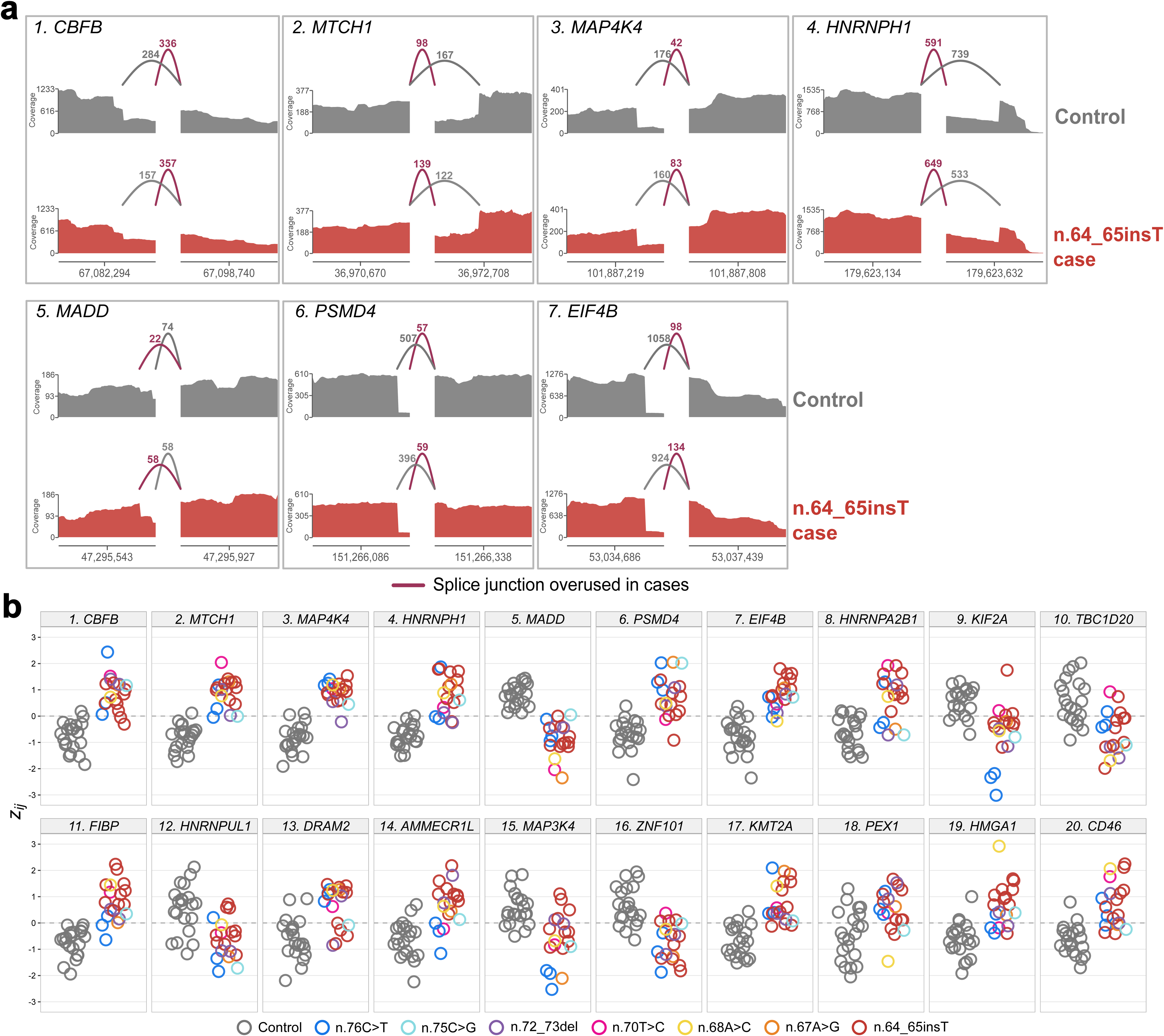
Effect sizes of differential splicing events in *RNU4-2* panel. **a,** Sashimi plots showing read coverage and junction-spanning read counts for the seven events comprising the *RNU4-2 panel*, in a control (grey) and an individual carrying the n.64_65insT variant (red). Arcs represent alternative splice junctions, with numbers indicating supporting reads; the splice junction preferentially used in cases are shown in red. **b,** Standardized splice-event predictors (*z*-scores) for each sample (*i*) and the top 20 ranked splicing events (*j*). *z*-scores were derived from logit-transformed, shrinkage-adjusted inclusion fractions. Colours signify the variant detected in cases.

**Extended Data Fig. 2.**
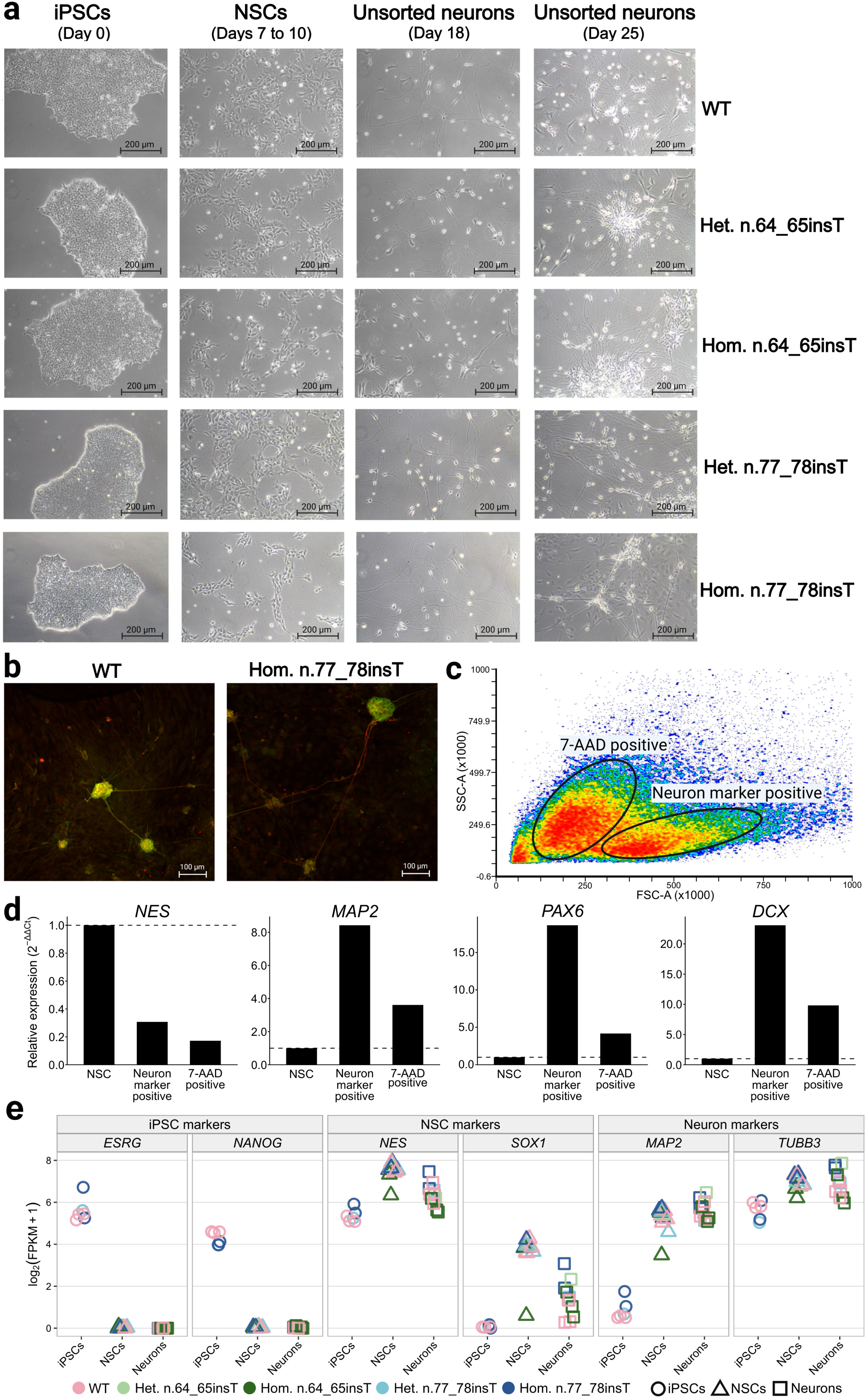
Morphological characterization and neuronal enrichment of RNU4-2 mutant cell cultures. **a,** Representative bright field microscopy images of WT and mutant cell lines at iPSC (day 0), NSC (passage 2 between days 7 and 10), unsorted neuron culture (day 18 and day 25) stages. **b,** Representative immunofluorescence microscopy images of day 22 differentiated WT and hom. n.77_78insT neurons. Cells were stained for synaptophysin (red) and PSD95 (green). Scale bars, 200 µm (**a**) and 100 µm (**b**). **c,** Representative FSC/SSC gate used to isolate cells for RNA-seq. **d,** RT-qPCR expression estimates of NSC (NES) and neuron markers (MAP2, PAX6 and DCX) for the two sorted subpopulations in the neuronal cultures and WT NSCs as a control. **e,** RNA-seq expression estimates of representative lineage markers for iPSCs (*ESRG* and *NANOG*), NSCs (*NES* and *SOX1*) and neurons (*MAP2* and *TUBB3*), expressed as log₂(FPKM + 1).

**Extended Data Fig. 3.**
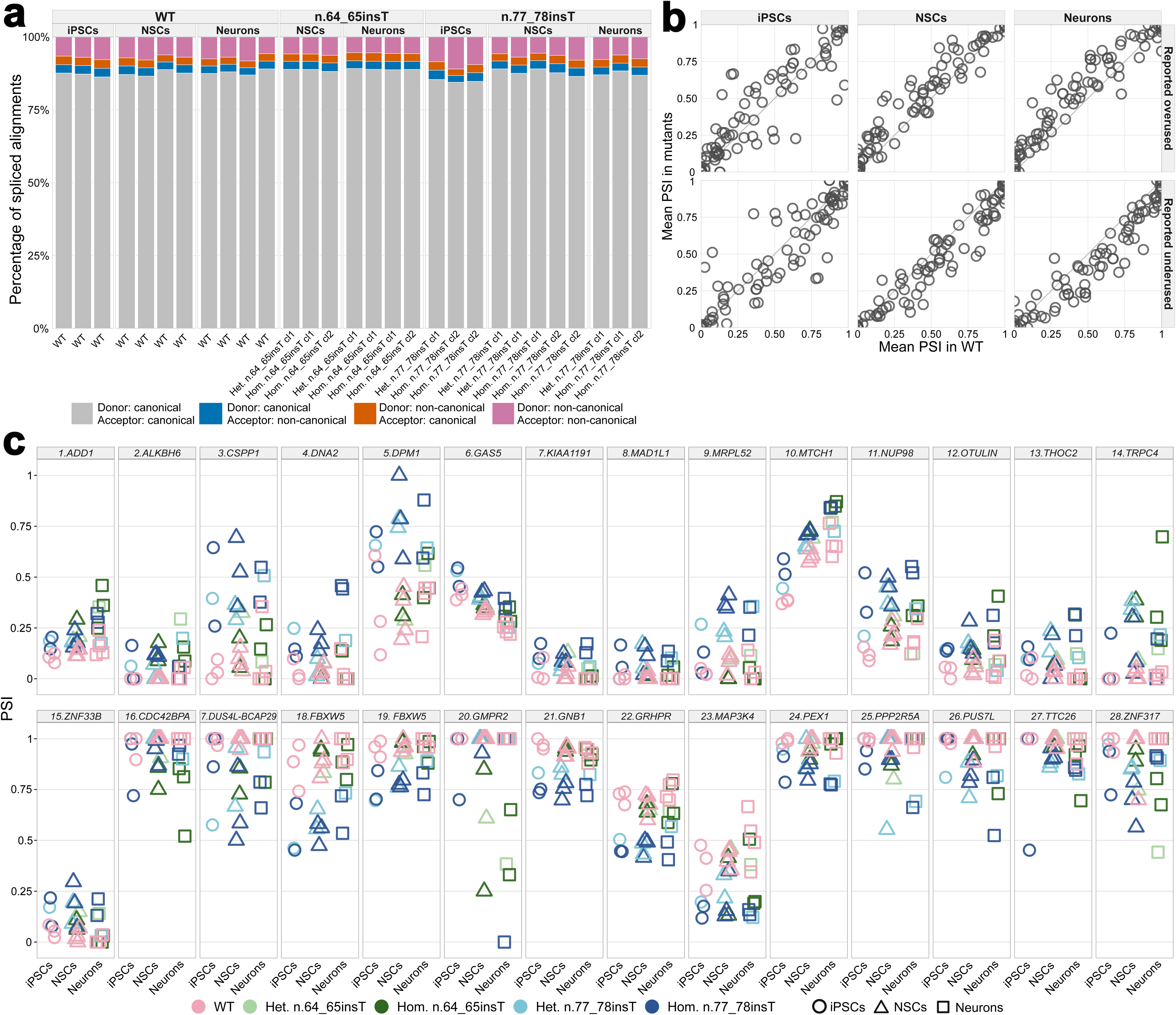
Splice-junction annotation and usage of previously reported RNU4-2-associated junctions in mutant cells. **a,** Proportions of splice-junction alignments classified according to canonical or non-canonical donor and acceptor splice sites in WT and mutant iPSCs, NSCs and neurons. **b,** Percent spliced in (PSI) in WT and mutant iPSCs, NSCs and neurons for junctions previously reported by Nava *et al.* as overused or underused in RNU4-2-associated neurodevelopmental disorder. **c**, PSIs for the events that were concordant and significant across the three cell types.

**Extended Data Fig. 4.**
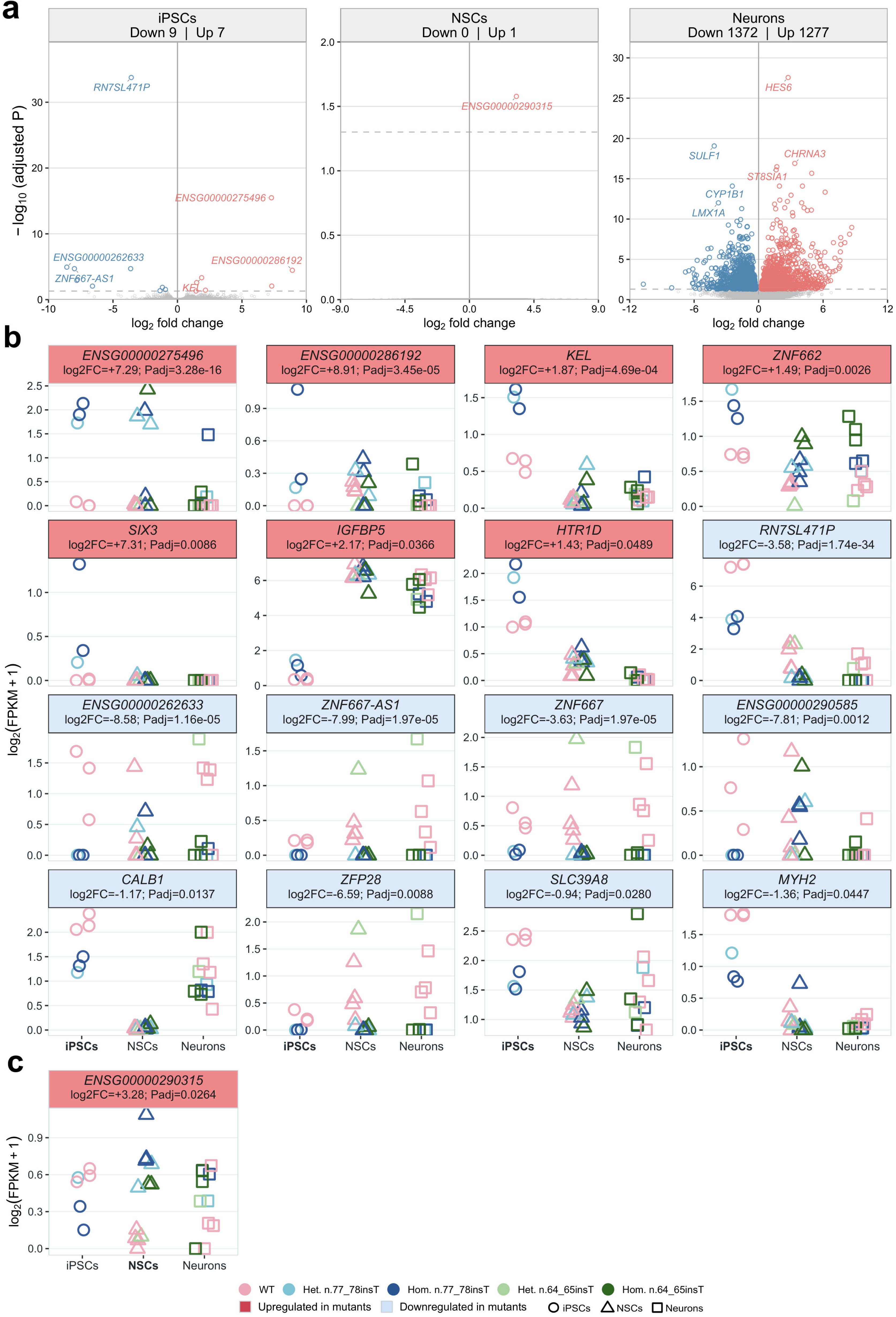
Differential gene expression between mutant and WT iPSCs, NSCs and neurons. **a,** Volcano plots showing log₂ fold changes and Benjamini–Hochberg-adjusted *P*-values. Significantly upregulated and downregulated genes are indicated in red and blue, respectively. **b,c,** Expression of differentially expressed genes in iPSCs (**b**) and NSCs (**c**) across all three cell types, shown as log₂(FPKM + 1). Each point represents an individual sample, coloured by genotype, with circles, triangles and squares representing iPSCs, NSCs and neurons, respectively. Light red and light blue title boxes indicate genes upregulated and downregulated in mutants, respectively. Gene titles show log₂ fold changes and Benjamini–Hochberg-adjusted *P*-values. Bold x-axis labels indicate the cell type in which differential expression was identified.

**Extended Data Fig. 5.**
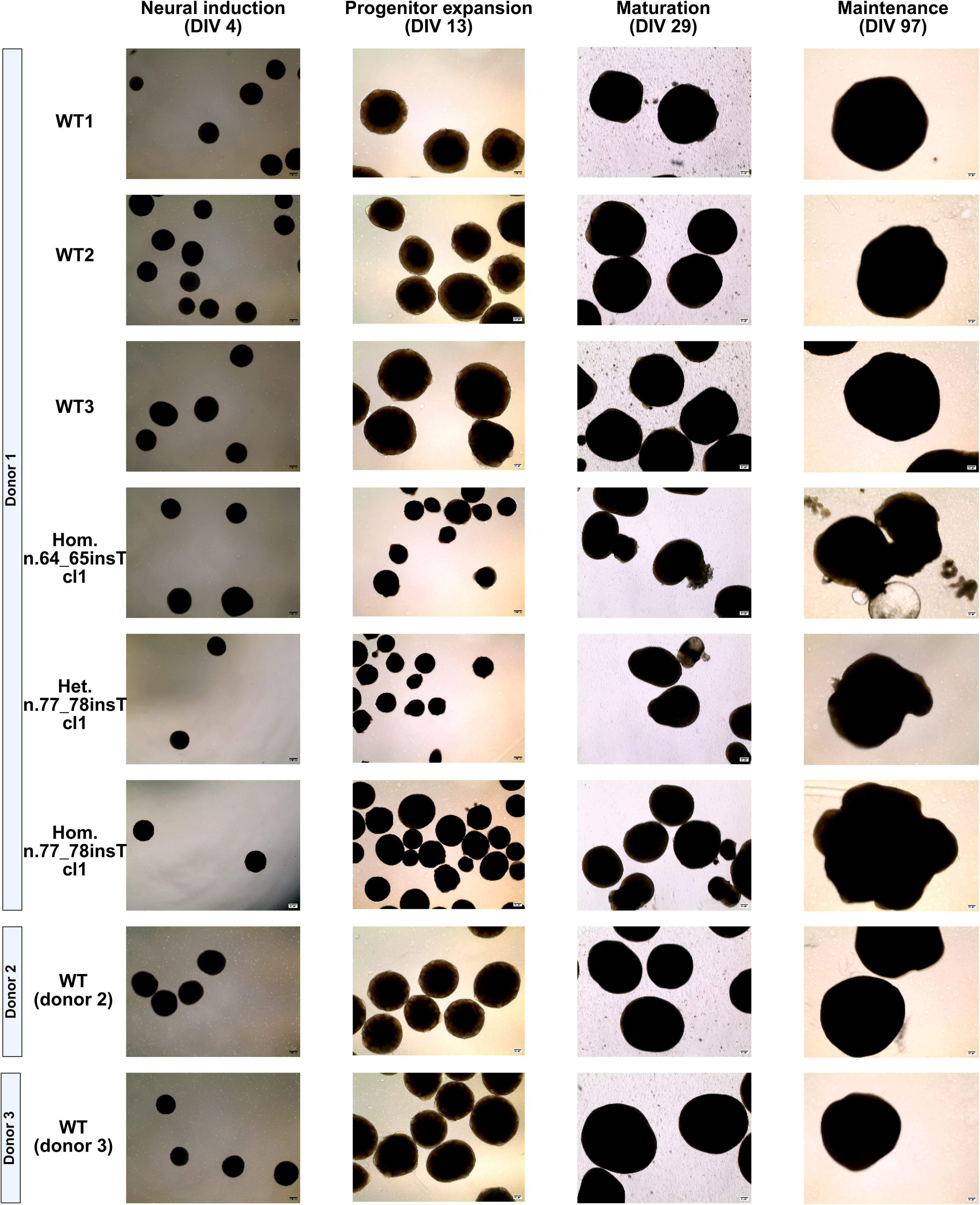
Brightfield images of brain organoids across developmental stages. Representative brightfield images of organoids from WT lines (Donor 1: WT1–3; Donor 2; Donor 3) and *RNU4-2* mutant lines (hom. n.64_65insT cl1; het. n.77_78insT cl1; hom. n.77_78insT cl1) at four developmental stages: neural induction (DIV 4), progenitor expansion (DIV 13), maturation (DIV 29), and maintenance (DIV 97). Scale bars, 200 µm.

**Extended Data Fig. 6.**
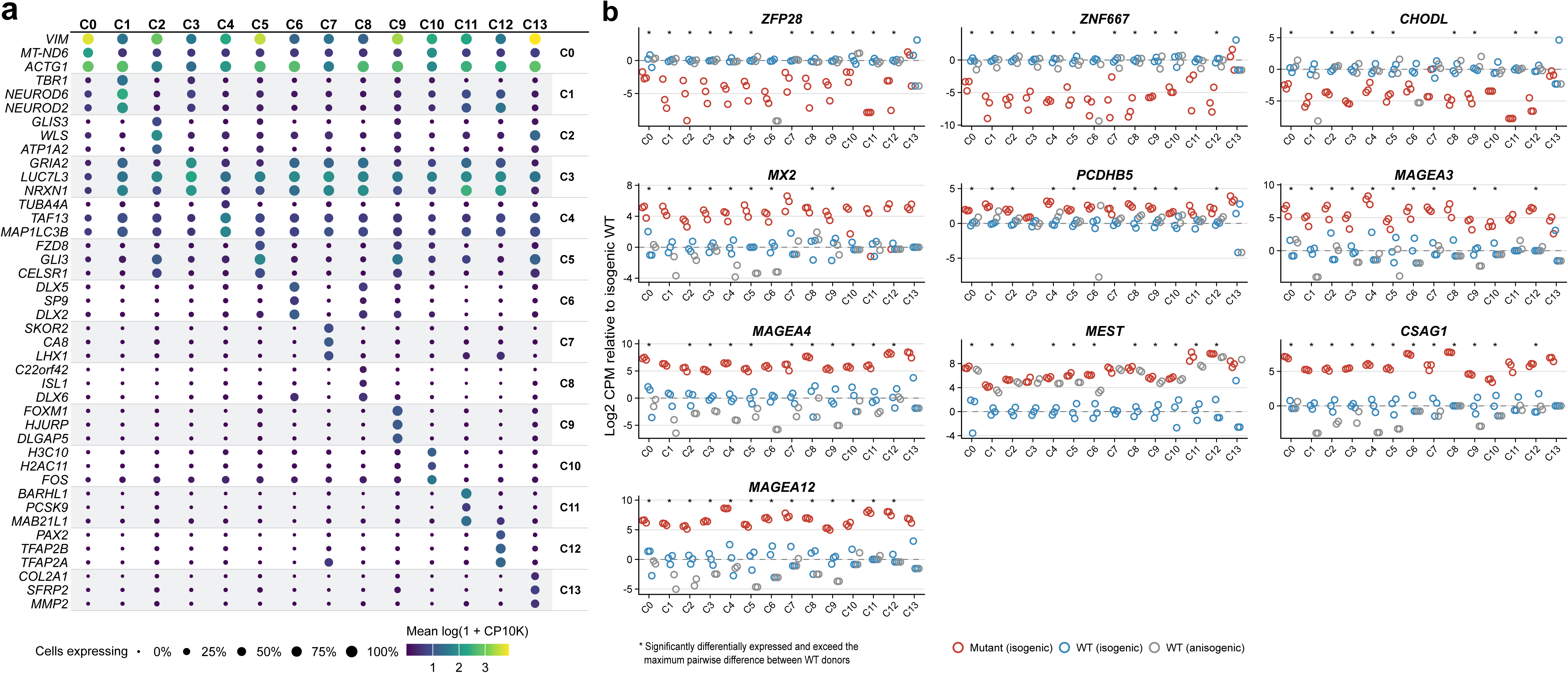
Marker gene expression and recurrent differential gene expression across brain organoid cell populations. **a,** Expression of three representative marker genes for each of the 14 cellular clusters identified by scRNAseq. Dot size indicates the percentage of cells expressing each gene within a cluster, and colour indicates mean log(1 + CP10K) expression. **b,** TMM-normalised log₂ counts per million relative to isogenic WT lines for recurrently differentially expressed genes across the 14 clusters. Individual circles represent lines: anisogenic WT (grey), isogenic WT (blue) and isogenic mutant (red). Asterisks indicate significant differential expression (FDR<0.05) between mutant and isogenic WT lines exceeding the maximal WT inter-donor variability.

**Extended Data Fig. 7.**
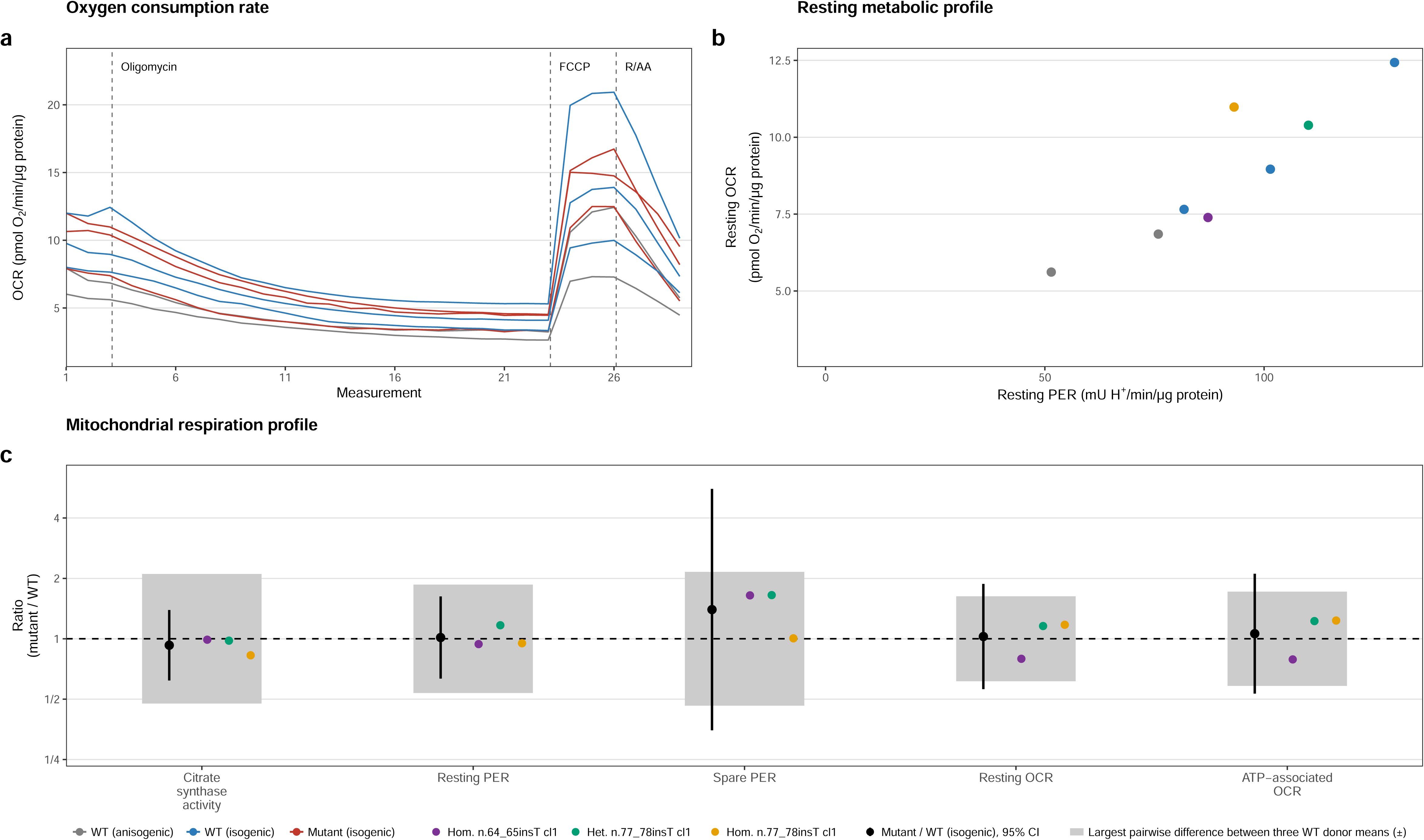
Seahorse cellular respirometry of RNU4-2 mutant organoids. **a**, Mean oxygen consumption rate (OCR) per line across the XF Cell Mito Stress Test. Dashed lines indicate sequential injections of oligomycin, carbonyl cyanide p-trifluoromethoxyphenylhydrazone (FCCP), and rotenone/antimycin A (R/AA). **b**, Resting metabolic profile: resting proton efflux rate (PER) versus resting OCR per line. **c**, Mutant / isogenic wild type (WT) ratio for citrate synthase activity, proxy for mitochondrial content, and four respirometry parameters. Black point and vertical line: ratio of mutant to isogenic WT geometric means with 95% CI, estimated by linear regression on line-level log geometric means. Grey band: largest pairwise difference between the three WT donor means on the log scale. Coloured dots: individual mutant line ratios relative to the isogenic WT geometric mean. Resting PER: PER at the last measurement before oligomycin. Spare PER: maximum PER following oligomycin minus resting PER (reflects the capacity to increase glycolytic flux above resting). Resting OCR: total OCR at the last measurement before oligomycin (reflects total oxygen consumption at resting conditions). ATP-associated OCR: resting OCR minus the minimum OCR following oligomycin (reflects ATP synthase-coupled respiration).

**Extended Data Fig. 8.**
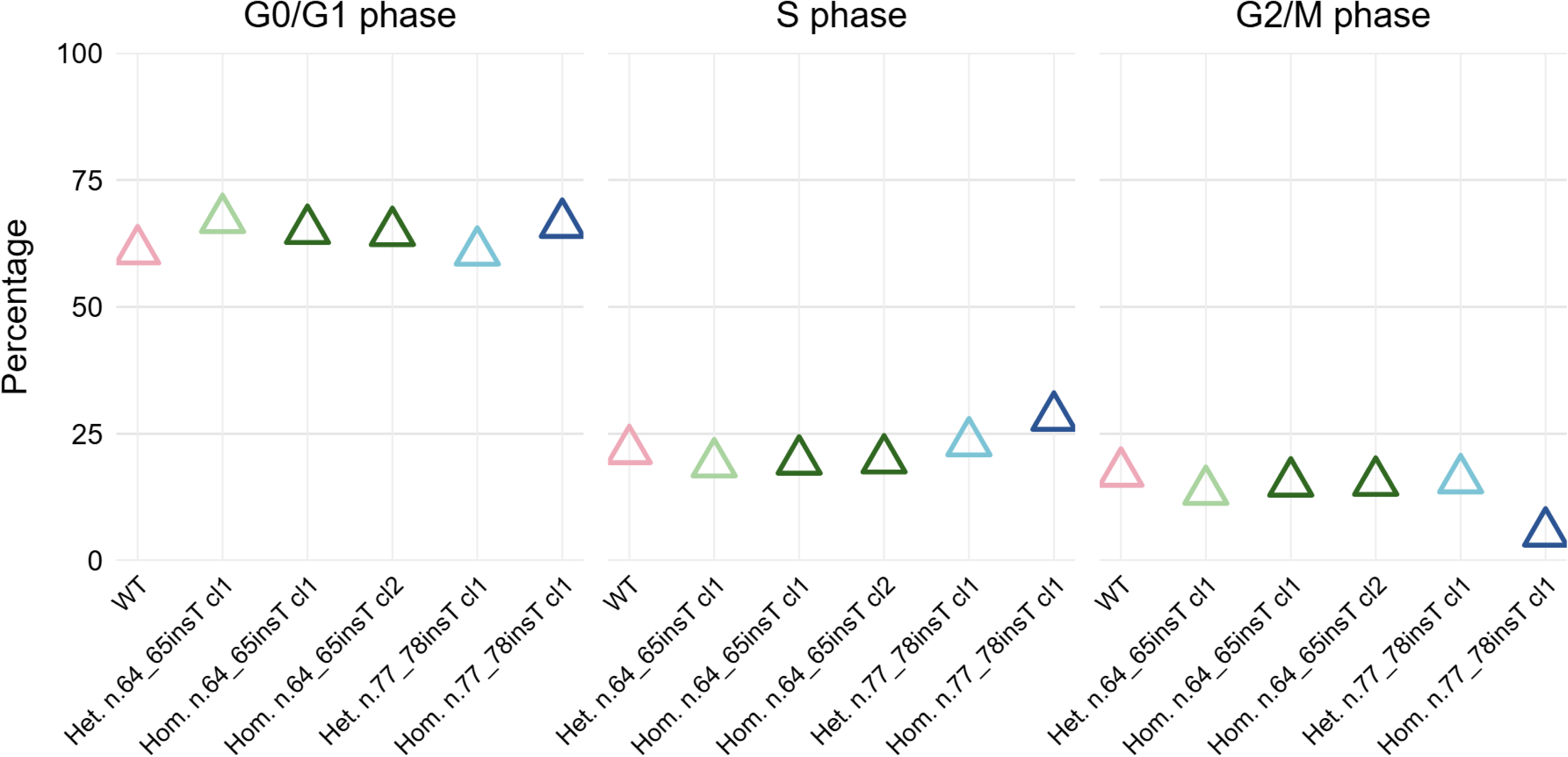
Cell-cycle distribution in *RNU4-2* mutant neural stem cells. Percentage of WT and *RNU4-2* mutant NSCs in G0/G1, S and G2/M phases, determined by flow cytometric analysis of DNA content following propidium iodide (PI) staining. Colours indicate genotype.

**Extended Data Fig. 9.**
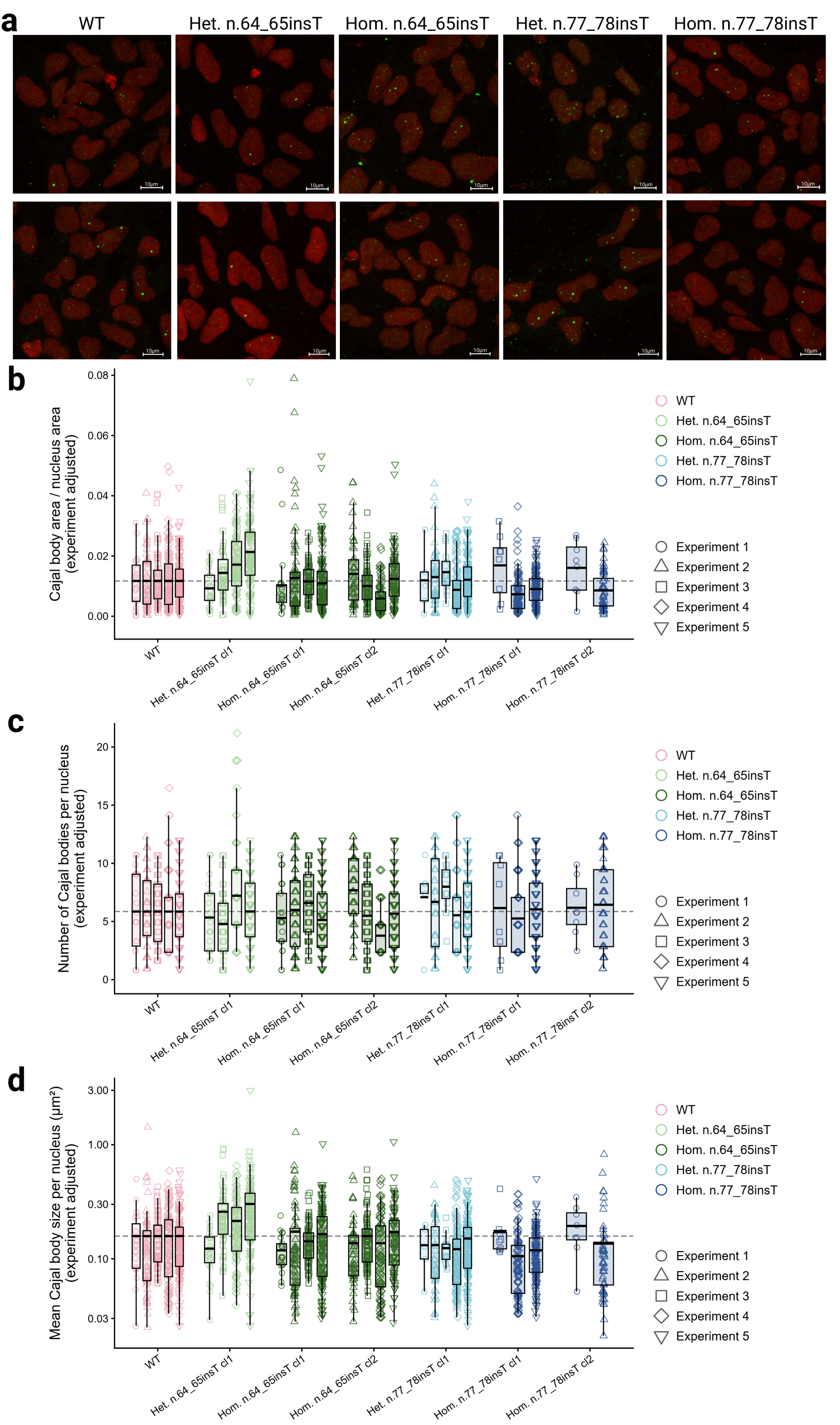
Cajal body organisation in *RNU4-2* mutant neural stem cells. **a,** Representative immunofluorescence images of Coilin-positive Cajal bodies in wild-type (WT) and *RNU4-2* mutant NSCs carrying heterozygous and homozygous n.64_65insT and n.77_78insT variants. Coilin is shown in green and nuclei (DRAQ5) in red. Scale bars, 10 µm. **b–d,** Quantification of the fraction of nuclear area occupied by Cajal bodies (fold change 1.03, 95% CI 0.59–1.80, *P*=0.88) **(b)**, number of Cajal bodies per nucleus (fold change 1.02, 95% CI 0.85–1.23, *P*=0.82) **(c)** and mean Cajal body area per nucleus (fold change 1.00, 95% CI 0.61–1.64, *P*=0.98) **(d)** in WT and *RNU4-2* mutant NSCs across five independent differentiations. Measurements were normalised to the WT mean within each experiment and rescaled to the overall WT mean across experiments. Shapes indicate independent differentiations. Boxes show the interquartile range, with central lines indicating arithmetic means and whiskers extending to 1.5 times the interquartile range.

**Extended Data Fig. 10.**
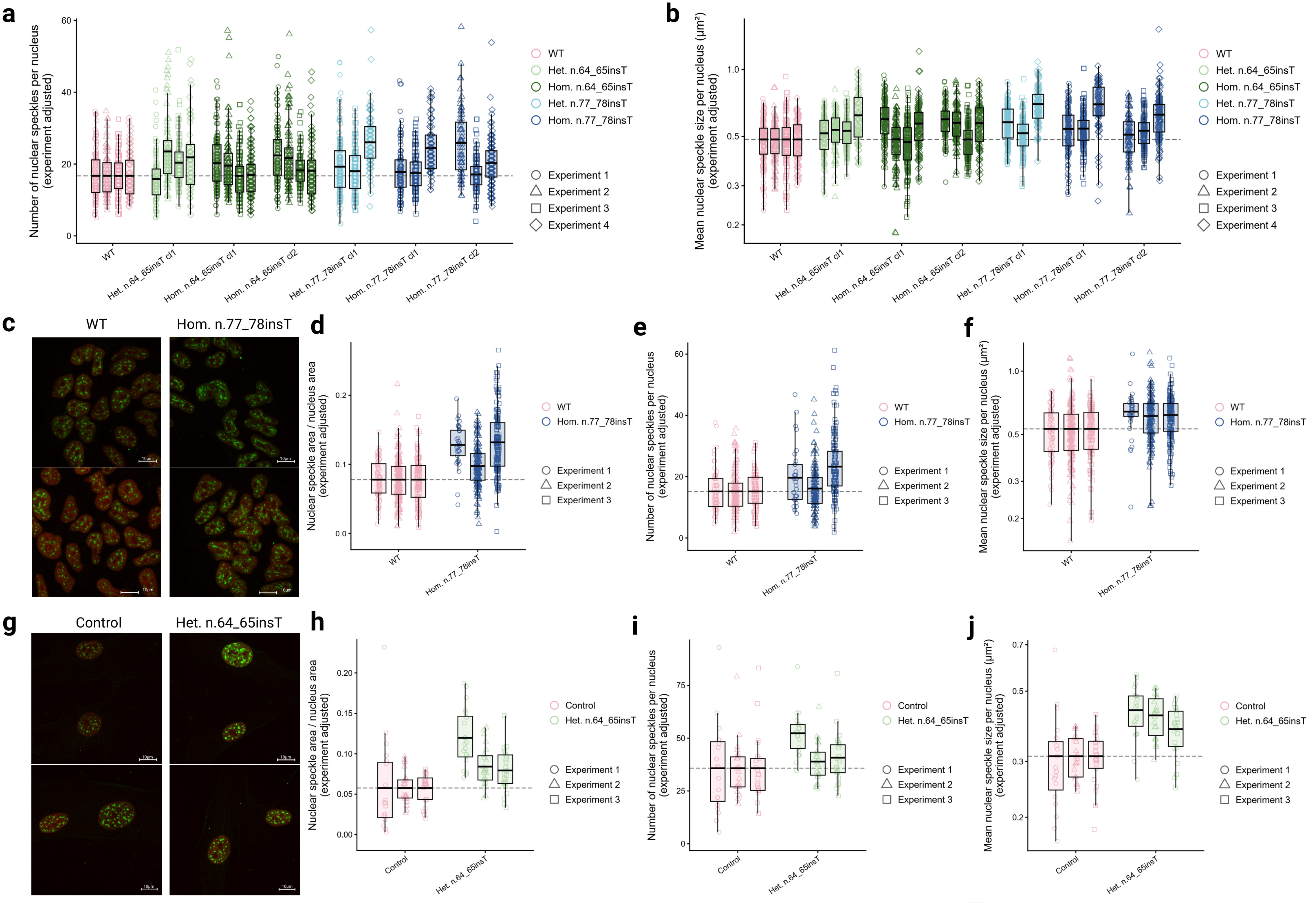
Nuclear speckle organisation in *RNU4-2* mutant neural stem cells and fibroblasts. **a,b,** Quantification of SC35-positive nuclear speckles per nucleus (fold change 1.20, 95% CI 1.04–1.39, *P*=0.016) **(a)** and mean nuclear speckle area per nucleus (fold change 1.15, 95% CI 1.06–1.26, *P*=2.7×10^-3^) **(b)** in wild-type (WT) and *RNU4-2* mutant NSCs carrying heterozygous and homozygous n.64_65insT and n.77_78insT variants across four independent differentiations. **c–f,** Representative immunofluorescence images **(c)** and quantification of the fraction of nuclear area occupied by SC35-positive nuclear speckles (fold change 1.60, 95% CI 1.02–2.51, *P*=0.047) **(d)**, nuclear speckles per nucleus (fold change 1.28, 95% CI 0.81–2.03, *P*=0.15) **(e)** and mean nuclear speckle area per nucleus (fold change 1.19, 95% CI 1.13–1.25, *P*=4.8×10⁻^3^) **(f)** in WT and homozygous n.77_78insT NSCs from an independent genetic background (QOLG1) across three independent differentiations. **g–j,** Representative immunofluorescence images **(g)** and quantification of the fraction of nuclear area occupied by SC35-positive nuclear speckles (fold change 1.87, 95% CI 0.59–5.86, *P*=0.14) **(h)**, nuclear speckles per nucleus (fold change 1.32, 95% CI 0.72–2.40, *P*=0.19) **(i)** and mean nuclear speckle area per nucleus (fold change 1.34, 95% CI 1.07–1.66, *P*=0.029) **(j)** in control and heterozygous n.64_65insT fibroblasts across three independent experiments. SC35 is shown in green and nuclei (DRAQ5) in red. Measurements were normalised to the WT mean within each experiment and rescaled to the overall WT mean across experiments. Shapes indicate independent experiments. Boxes show the interquartile range, with central lines indicating arithmetic means and whiskers extending to 1.5 times the interquartile range. Scale bars, 10 µm (**c,g**).

## Supplementary Table Legends

**Supplementary Table 1 Characteristics of the 20 highest-ranked splicing biomarker events.**

**Supplementary Table 2 Overview of 2D cell culture experiments.**

**Supplementary Table 3 Overview of brain organoid experiments.**

**Supplementary Table 4 Differential usage of alternative 3′ splice sites (A3SS) in iPSCs, NSCs and neurons from 2D cultures.**

**Supplementary Table 5 Differential usage of alternative 5′ splice sites (A5SS) in iPSCs, NSCs and neurons from 2D cultures.**

**Supplementary Table 6 Differential usage of mutually exclusive exons (MXE) in iPSCs, NSCs and neurons from 2D cultures.**

**Supplementary Table 7 Differential intron retention (RI) in iPSCs, NSCs and neurons from 2D cultures.**

**Supplementary Table 8 Differential exon skipping (SE) in iPSCs, NSCs and neurons from 2D cultures.**

**Supplementary Table 9 Concordant differential A5SS usage across iPSCs, NSCs and neurons.**

**Supplementary Table 10 Significantly differentially expressed genes in iPSCs.**

**Supplementary Table 11 Significantly differentially expressed genes in NSCs.**

**Supplementary Table 12 Significantly differentially expressed genes in neurons.**

**Supplementary Table 13 Leading-edge genes of enriched biological processes in neurons.**

**Supplementary Table 14 Cell numbers per brain organoid and cell population.**

**Supplementary Table 15 Significantly differentially expressed genes across brain organoid cell populations.**

**Supplementary Table 16 Numbers of concordantly dysregulated genes between 2D cultures and brain organoids.**

**Supplementary Table 17 Genes concordantly dysregulated between 2D cultures and brain organoids.**

